# Machine-learning inference of alternative lengthening of telomeres (ALT) from tumor sequencing defines the pan-cancer ALT landscape

**DOI:** 10.64898/2026.11.30.26369337

**Authors:** Harshit Sahay, Divya Koyyalagunta, Madison Rex, Yongyan Zhang, Oluchi Ezekwenna, Simran Chhabria, Leah Morales, Madison Darmofal, Juan Blanco Heredia, Pier Selenica, Pallavi Akella, Satshil Rana, Ritika Kundra, Angela Rose Brannon, Narasimhan Agaram, Sujana Movva, William Tap, Viviane Tabar, Justin Jee, Nikolaus Schultz, Diana Mandelker, Jorge S. Reis-Filho, Britta Weigelt, Jian Carrot-Zhang, Agnel Sfeir, Quaid Morris, Bill Diplas

## Abstract

Alternative lengthening of telomeres (ALT) sustains replicative immortality in 10–15% of cancers, yet clinical detection remains limited by the lack of scalable assays and unreliable *ATRX/DAXX* genetic surrogates. We developed a machine learning classifier using off-target reads from the FDA-authorized MSK-IMPACT sequencing panel, trained against C-circle measurements, and mapped ALT across 78,709 tumors representing 81 cancer types.

Predicted ALT prevalence varied by more than 40-fold across lineages, revealing previously unrecognized ALT-positive subsets in cancers traditionally considered ALT-negative. *ATRX/DAXX* genotype misclassified ALT in both directions, while *ATRX* helicase-domain missense variants emerged as an ALT-permissive class beyond truncation mutations. ALT was associated with RB1 loss, genomic instability, and lineage-specific patterns of metastasis and clinical outcome. This pan-cancer atlas establishes a scalable approach to identify ALT in routine tumor sequencing, enabling patient stratification for ALT-targeted therapies while providing a resource to study the genetic determinants and biology of this telomere maintenance mechanism.

## Introduction

The ability to divide indefinitely is a defining feature of cancer, enabled by telomere maintenance mechanisms that counteract the progressive telomeric attrition accompanying cell division^1^. Roughly 85-90% of tumors reactivate telomerase^2^, whose catalytic subunit, TERT, is silenced in most adult cells but is re-expressed through activating promoter mutations, gene amplifications, or rearrangements^3-7^. The remaining 10-15% largely depend on alternative lengthening of telomeres (ALT), a recombination-driven mechanism^8-12^ often associated with loss-of-function alterations in *ATRX* and *DAXX*, subunits of a histone chaperone complex that deposits the histone H3.3 at telomeric and pericentromeric heterochromatin. ALT is significantly enriched in high-grade gliomas, sarcomas, neuroblastomas, and pancreatic neuroendocrine tumors^13-26^, aggressive malignancies with limited treatment options.

ALT proceeds through a break-induced replication (BIR)–like process in which one telomere invades another and is extended by POLD3/POLD4-dependent conservative DNA synthesis, opposed by BLM–TOP3A–RMI1/2 (BTR) mediated dissolution of recombination intermediates^10,12^. This produces a characteristic constellation of molecular features: long and heterogeneous telomeres, abundant extrachromosomal telomeric C-circles^27^, telomere-containing ALT-associated promyelocytic leukemia (PML) bodies (APBs)^28^, high levels of telomeric repeat-containing RNA (TERRA)^29^, and an increased burden of telomere variant repeats^30^ that create high-affinity binding sites for the orphan nuclear receptors COUP-TF2 and TR4^31^.

The mechanisms that sustain ALT also render it vulnerable to therapeutic targeting. Reliance on recombination and chronically elevated replication stress can sensitize ALT-positive cells to agents that further exacerbate replication stress^32,33^. These dependencies have motivated preclinical efforts to target ALT, most prominently through ATR inhibition^32, 33^, and targeting FANCM^34-36^ and SMARCAL1^37-39^. Early clinical evidence is emerging. Recently, a patient with ALT-positive metastatic melanoma was reported to show an exceptional response to the ATR inhibitor camonsertib, accompanied by tumor shrinkage and reduced ALT activity^40^. ALT also carries prognostic significance, though the direction and magnitude of these associations vary by tumor type and remain incompletely characterized^25^. Selecting patients for ALT-directed therapy and clinical risk stratification both require reliable identification of ALT-positive patient tumors. Despite this, ALT assessment is not part of routine clinical care.

Two key challenges account for this. First, functional ALT assays such as the C-circle assay, immunofluorescence-based detection of APBs, and telomere-FISH provide gold-standard evidence of ALT but are labor-intensive and not integrated into routine clinical workflows. As a result, the largest functional surveys of ALT comprise at most a few thousand specimens. Second, *ATRX/DAXX* loss, the most well-known genotypic marker, is an incomplete surrogate for ALT. *ATRX/DAXX* loss induces ALT only in a cell-line-dependent manner *in vitro*^41,42^, ALT-positive tumors without any *ATRX/DAXX* alterations are well-documented^43,44^, and a growing set of additional ALT regulators extends the genetic spectrum well beyond these two genes^45^. No single-gene test is thus adequate for detecting ALT in the clinic.

Inferring telomere maintenance mechanisms directly from next-generation sequencing (NGS) offers a way around both obstacles. ALT activity leaves quantifiable traces in sequencing data, including increased telomeric content and heterogeneous variant repeats^46,47^, telomeric fusions^48^, ectopic telomeric repeats^49^, and distinct transcriptional programs^50,51^. Classifiers built on these signals can predict ALT from whole-genome sequencing, transcriptomic, and proteomic profiles. However, existing models for ALT detection have been limited in scale because few tumors carry both sequencing data and gold-standard functional labels. Effectively, existing models have been trained on specific histologies, or on *ATRX/DAXX* status alone^46^. Whole-genome and transcriptomic sequencing are also rarely used in routine care, constraining the deployment of existing models further. These constraints have limited sequencing-based studies of ALT to relatively small tumor cohorts with limited clinical annotation, or cell-line models, thereby restricting a systematic investigation of ALT across diverse cancer types.

Here, we developed a scalable machine-learning approach to infer ALT from tumor sequencing data obtained during routine clinical care. We first measured ALT activity using the C-circle assay in >700 tumors profiled with MSK-IMPACT, an FDA-authorized targeted sequencing panel. We then analyzed typically discarded off-target sequencing reads to quantify telomere content and repeat composition and used C-circle assay measurements to train an ALT classifier. Applying this approach to 78,709 clinically annotated tumors across 81 tumor types, we generated a pan-cancer landscape of ALT activity. Predicted ALT prevalence recapitulated known patterns, while establishing its prevalence across over 536 histologies, most of which had not been previously assessed for ALT activity. Strikingly, 55% of predicted ALT-positive tumors in ALT-enriched histologies lacked truncating alterations in *ATRX* or *DAXX*. We identified missense variants clustering in the ATRX helicase domain and the DAXX H3.3 binding pocket, implicating additional classes of alterations in ALT. *RB1* loss emerged as the strongest ALT-associated lesion in tumors lacking alterations in *ATRX, DAXX*, or *TERT*, and ALT exhibited lineage-dependent associations with prognosis and metastatic progression. Together, this study establishes the largest pan-cancer landscape of ALT to date, revealing lineage-specific genetic determinants and clinical associations. This resource provides a foundation for investigating ALT biology, identifying new pathway dependencies, and developing ALT-directed therapeutic strategies.

## Results

### A pan-cancer cohort for systematic interrogation of ALT

To define the landscape of ALT across human cancers, we assembled a cohort of 78,709 tumors from 67,162 patients spanning 81 tumor types, all prospectively profiled during routine clinical care using MSK-IMPACT^52-54^, an FDA-authorized hybrid-capture panel targeting up to 505 cancer-associated genes, including the telomere-maintenance genes *ATRX, DAXX*, and *TERT* (**Table S1**). Each tumor was sequenced alongside a patient-matched blood specimen, enabling identification of somatic single-nucleotide variants, copy-number alterations, and structural rearrangements (**Fig. 1A**). Residual tumor DNA was available for direct ALT measurement by C-circle assay^27^ (**Fig. 1A**). The cohort is approximately 7-fold larger than the TCGA Pan-Cancer Atlas, spanning 2.6-fold as many cancer types and 4.5-fold as many histologies (**Fig. 1B**). This scale and histologic diversity provide an unprecedented opportunity to investigate the genetic determinants and distribution of ALT across human cancers.

**Figure 1.**
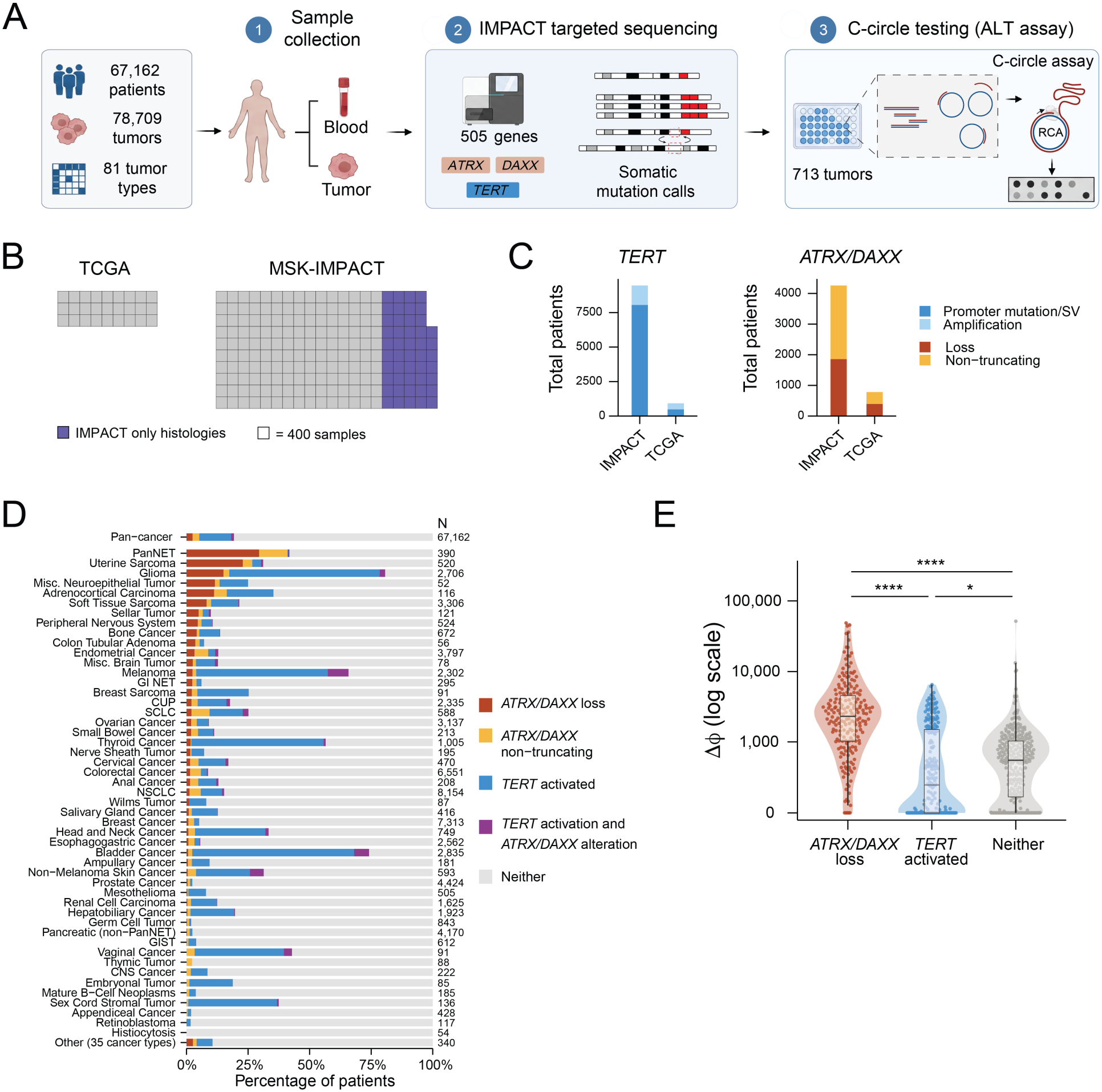
A pan-cancer clinical sequencing cohort for systematic interrogation of ALT. **(A)** Study schematic. We assembled a cohort of 78,709 tumors from 67,162 patients from the MSK-IMPACT clinical sequencing cohort for this study. Tumors and matched blood samples from patients presenting at Memorial Sloan Kettering Cancer Center were sequenced using the MSK-IMPACT sequencing platform. Tumor DNA from 713 patient samples was used to perform C-circle assays to detect ALT. (**B**) Cohort composition relative to the TCGA Pan-Cancer Atlas. Each square represents 400 samples. Histologies present in TCGA are colored in gray, while those unique to MSK-IMPACT are colored purple. (**C**) Left, total number of patients with *TERT* activating alterations (promoter mutations, structural variants, and *TERT* gene amplifications). Right, *ATRX*/*DAXX* alterations (loss or other non-truncating mutations) in the MSK-IMPACT cohort. Counts are reported in comparison to TCGA (see **Methods)**. (**D**) Prevalence of canonical genotypes associated with telomere maintenance across the cancer types in this study (see **Methods**). Bars show the percentage of patients in each class, with the number of patients listed on the side. Cancer types with more than 50 patients are shown individually, ordered by frequency of *ATRX/DAXX* loss. Patients with rarer cancers (50 or fewer patients) are pooled in “Other”. (**E**) Violin plot of ΔΦ values from C-circle assay on tumor genomic DNA from tumor samples with available IMPACT sequencing, stratified by genomic subgroup. RCA: Rolling circle amplification; NET: neuroendocrine tumor; PanNET: pancreatic NET; GIST: gastrointestinal stromal tumor; SCLC: small cell lung cancer; NSCLC: Non-small cell lung cancer; CUP: Cancer of unknown primary.

Because *ATRX/DAXX* and *TERT* alterations are widely used as genomic surrogate markers for distinct telomere maintenance mechanisms, we first mapped their prevalence across the cohort (**Fig. 1C, Tables S2 and S3**). Their distribution was broadly consistent with previous studies but revealed substantial variation across individual cancer histologies (**Fig. 1D, Fig. S1**). *ATRX/DAXX* loss was most common in pancreatic neuroendocrine tumors (30%), uterine sarcomas (23%), and gliomas (15%) (**Fig. 1D**), predominantly involving *ATRX*, except in certain endocrine tumors, including pancreatic neuroendocrine and thyroid cancers, where *DAXX* alterations were also prominent (**Fig. S2A**). Within these cancer types, *ATRX/DAXX* loss was concentrated in specific histologies, including astrocytomas and complex-karyotype sarcomas. Notable enrichment was also observed in otherwise low-prevalence cancer types, including mucosal melanoma and Hürthle cell thyroid carcinoma (**Fig. S1**). Although *ATRX/DAXX* loss was rare in epithelial carcinomas (1.4%), the cohort included 687 carcinomas with *ATRX/DAXX* loss (**Fig. S2B**), providing an opportunity to investigate their association with ALT in cancers where this relationship remains poorly understood.

*TERT* activating alterations were particularly prevalent (53-66%) in glioma, bladder cancer, melanoma, and thyroid cancer (**Fig. 1D**). Consistent with previous reports^52,55^, promoter mutations accounted for >95% of *TERT-*activating events in these cancer types, whereas *TERT* amplification predominated among TERT-altered lung cancers and uterine sarcomas (56-84% of patients) (**Fig. S2A**). *TERT* activation and *ATRX/DAXX* loss were largely mutually exclusive, consistent with their association with distinct telomere maintenance pathways. Only 177 tumors (0.2%) harbored alterations in both pathways, typically in the context of elevated mutational burden (**Fig. S2C**). However, 80.7% of patients (n = 54,213) harbored neither *ATRX/DAXX* nor *TERT* alterations, highlighting the substantial limitations of genotype-based inference and the need for a direct, scalable approach to identify ALT across cancers.

### C-circle profiling reveals discordance between ALT and genotype

To establish functional ALT labels for classifier training, we performed the C-circle assay on genomic DNA from 713 tumors previously profiled by MSK-IMPACT (**Fig. 1E**). The assayed set spanned all canonical telomere maintenance mechanism-associated genotypes, including 200 tumors with *ATRX/DAXX* loss, 216 with *TERT* activating alterations, and 297 with neither. Despite constraints imposed by sample availability, the assayed tumors represented a broad range of cancer types and histologies, supporting generalization of downstream models (**Fig. S2D**). As expected, *ATRX/DAXX* altered tumors exhibited higher C-circle signals than *TERT*-activated or *ATRX/DAXX/TERT* wild-type tumors, although substantial heterogeneity was observed within the *ATRX/DAXX-*altered group (**Fig. 1E**). Elevated C-circle signals were detected in a small subset of *ATRX/DAXX/TERT* wild-type tumors and of *TERT*-altered tumors. Together, these findings demonstrate that *ATRX/DAXX* loss is neither necessary nor sufficient for detectable C-circle activity, extending observations from cell lines and smaller cohorts^41,56^ to a large, histologically diverse tumor set. Importantly, these functional measurements provided the basis for developing an ALT classifier that does not rely on canonical genotype alone.

### Off-target reads from clinical sequencing capture telomeric features that predict ALT

To extend ALT detection beyond tumors with available DNA for C-circle assays, we asked whether off-target reads from clinical sequencing could predict ALT status. MSK-IMPACT uses hybridization capture to enrich for targeted genomic regions^53^, but a substantial fraction of sequencing reads come from off-target regions^57,58^, and are typically discarded. Across 11,993 IMPACT-sequenced tumor and matched normal samples, an average of 57.9% of tumor reads mapped on-target and 32.5% outside the panel design, with similar proportions in matched normal samples (**Fig. 2A**). A fraction of the off-target reads originate in telomere regions. Using TelomereHunter^59^, we extracted unmapped or poorly mapped reads containing canonical (TTAGGG)n or variant telomeric repeats from tumor and matched-normal BAM files. Telomere read counts varied over five orders of magnitude across the cohort (median 235, IQR 80-639), with a pronounced right tail of telomere-rich tumors (**Fig. 2B**, inset). From these reads, we derived depth-normalized estimates of total telomeric content and telomere variant repeat (TVR) composition, distinguishing singletons, variant hexamers embedded in canonical tracts, and variants in arbitrary contexts **(Fig. S3A)**.

**Figure 2.**
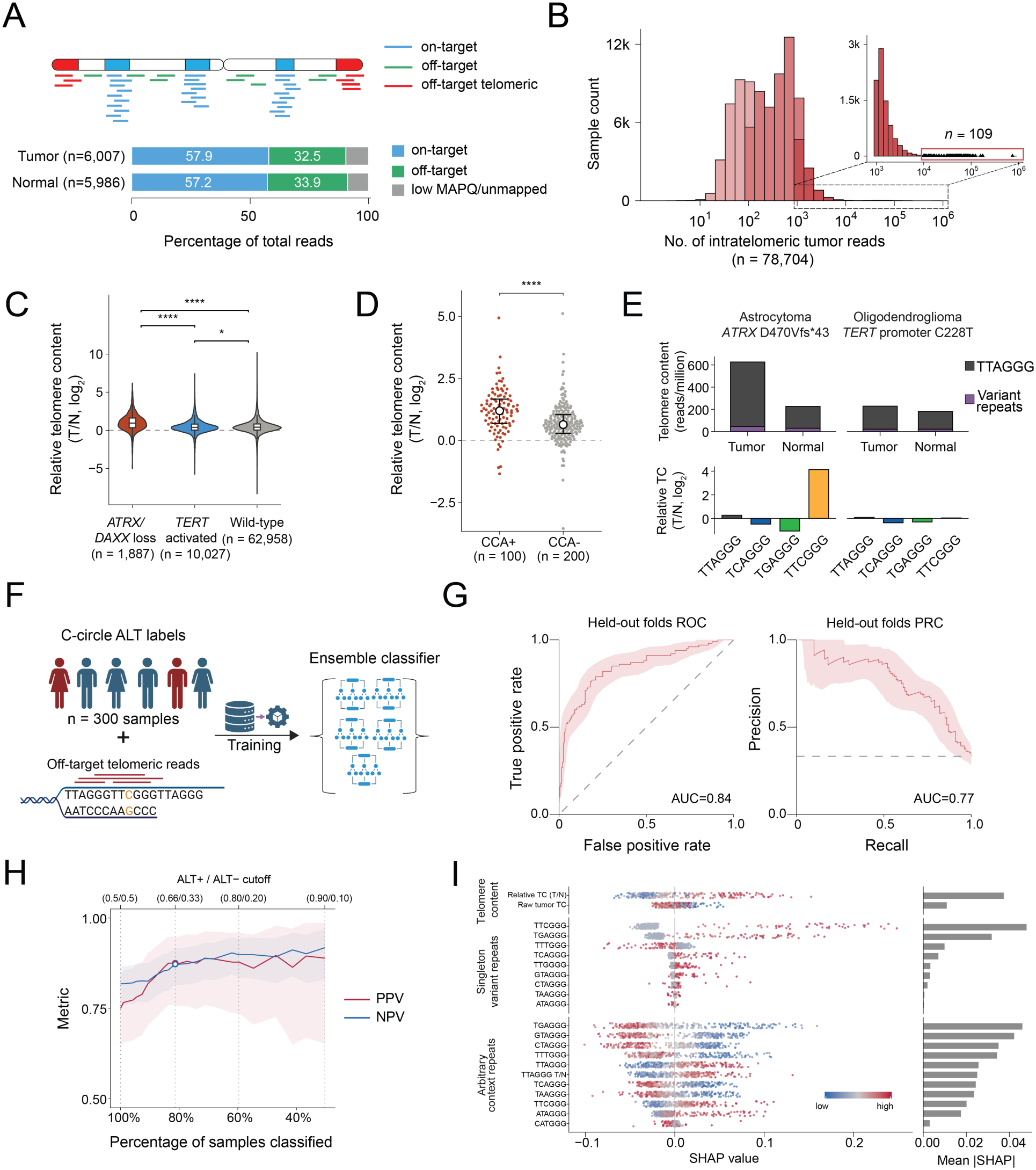
Telomeric features recovered from off-target reads enable accurate ALT prediction. **(A)** Top: schematic for on-target, off-target and telomeric reads. Bottom: mean fraction of on-target, off-target, and unmapped reads in MSK-IMPACT sequenced tumors (n = 6,007) and normal (n = 5,986) samples. **(B)** Distribution of total intratelomeric tumor reads across the cohort, as found using TelomereHunter. The inset shows a subset of the cohort with >1000 intratelomeric reads in the tumor sample. **(C)** Relative telomeric content (log_2_ T/N tel. cont.) for tumors in each genotype group: *ATRX/DAXX* loss, *TERT*-activated and *ATRX/DAXX/TERT* wild-type. Violins show the full distribution; inner boxes show the median and IQR. **** = P < 0.0001, * = P < 0.05, two-sided Wilcoxon rank-sum test. **(D)** Relative telomeric content in the 300 C-circle-labeled training tumors: C-circle-positive (CCA+, n = 100) and C-circle-negative (CCA−, n = 200). Points show individual tumors; white circles and bars show the median and IQR. **** = P < 0.0001, two-sided Wilcoxon rank-sum test. **(E)** Telomeric repeat compositions, as reported by TelomereHunter, for *ATRX*-truncated, *IDH*-mutant astrocytoma (left, likely ALT), and an oligodendroglioma with a *TERT-*promoter mutation (right, likely telomerase-based maintenance). Top: telomeric content in tumor and matched normal, split into canonical TTAGGG (gray) and pooled variant repeats (purple). Bottom: log2 tumor/normal (T/N) ratio for each repeat. **(F)** Classifier schematic. Telomeric features from off-target reads in 300 C-circle-labeled tumors (100 ALT-positive, 200 ALT-negative) were used to train an ensemble of five random forests, one per fold of a stratified five-fold cross-validation. Each model was calibrated using Platt scaling. **(G)** Receiver operating characteristic (left) and precision–recall (right) curves for pooled held-out predictions (n = 300). Shading shows 95% bootstrap confidence bands (2,000 resamples). AUROC 0.84 (95% CI 0.79–0.89). AUPRC 0.77 (95% CI 0.68–0.84). Dashed lines mark a baseline classifier with no skill (0.5 for AUROC and the positive fraction = 0.33 for AUPRC). **(H)** Held-out PPV and NPV across symmetric paired decision thresholds. Shading shows 95% Clopper–Pearson confidence intervals. Tumors scoring between the ALT-positive and ALT-negative cutoffs are left unclassified. The x-axis gives the percentage of held-out tumors called. The top axis labels example cutoff pairs (ALT+/ALT−), and open circles mark the 0.66/0.33 cutoffs used for downstream analysis. **(I)** SHAP attributions for features, grouped by feature type (telomeric content, singleton TVRs, arbitrary-context TVRs) and ordered by mean |SHAP| within each group. Left: per-tumor out-of-fold SHAP values (n = 300), colored by the within-feature rank of the feature value (low to high). Right: mean |SHAP|. SHAP values are on the uncalibrated random-forest probability scale. Arbitrary-context TVRs are per intratelomeric read. TC: telomere content; T/N: tumor/normal; MAPQ: mapping quality; CCA: C-circle assay; AUC: area under the curve; ROC: receiver operating characteristic; PRC: precision-recall curve; PPV: positive predictive value; NPV: negative predictive value.

These features tracked known telomere-maintenance genotypes: relative telomeric content was higher in *ATRX/DAXX* loss tumors than in *TERT*-activated or wild-type tumors, whereas *TERT*-activated and wild-type tumors showed comparable distributions (**Fig. 2C**). To establish a high-confidence reference set for classifier training, we selected the 100 *ATRX/DAXX* loss tumors with the strongest C-circle signals, all exceeding the HeLa control, as ALT-positive cases, and the 100 *TERT*-activated and 100 *ATRX/DAXX/TERT* wild-type tumors with the weakest C-circle signal within their respective groups as ALT-negative cases (n = 300; **Fig. 2F**). ALT-positive tumors had significantly higher relative telomeric content than ALT-negative tumors (P<0.0001; **Fig. 2D**), but substantial overlap between the distributions indicated that telomeric content alone was insufficient to reliably distinguish ALT status.

Beyond total telomeric content, ALT-positive and ALT-negative tumors also differed in telomere variant repeat (TVR) composition (**Fig. 2E**), consistent with whole-genome studies in which repeat composition added discriminative power beyond content alone^47^. We therefore trained a supervised random forest ensemble using the full set of sequencing-derived telomeric features. Model training employed stratified five-fold cross-validation, with Platt scaling for probability calibration and aggregation of fold-specific predictions into a calibrated ensemble (**Fig. 2F**, right). Across held-out folds, the classifier achieved an area under the receiver operating characteristic curve (AUROC) of 0.84 (95% CI: 0.79-0.89) and an area under the precision-recall curve (AUPRC) of 0.77 (95% CI: 0.68-0.84), compared with chance baselines of 0.5 and 0.33, respectively (**Fig. 2G**). Because our goal was to identify tumors with high-confidence ALT predictions rather than force a binary classification of every sample, we introduced an intermediate probability range in which tumors remained unclassified (**Fig. 2H**). Using thresholds of ≥0.66 for ALT-positive and ≤0.33 for ALT-negative predictions, the classifier assigned a confident ALT status to 81% of samples, achieving 96% specificity and 67% sensitivity among classified cases (positive predictive value [PPV], 0.88; negative predictive value [NPV], 0.87).

To identify the features underlying classifier predictions, we examined Shapley additive explanation (SHAP) values, which highlighted contributions from both telomeric content and TVR composition (**Fig. 2I, Fig. S3B**). Relative telomere content ranked among the strongest predictors, with higher values favoring ALT-positive classification (AUROC 0.70; **Fig. S3B, C**), whereas raw tumor telomere content, computed without the matched normal showed little discriminatory power (AUROC 0.55; **Fig. S3D, E**). Thus, normalization to matched-normal DNA substantially improved the ability of telomeric content to distinguish ALT-positive from ALT-negative tumors.

Several TVR features also contributed strongly, with predictive effects that depended on sequence context. Singleton variants ([(TTAGGG)_3_-NNNGGG-(TTAGGG)_3_]) predominantly favored ALT-positive calls, whereas the same variants in arbitrary sequence contexts more often favored ALT-negative predictions, an inversion observed in 4 of the 8 variants detected in both contexts (**Fig. 2I, Fig. S3F**). Although relatively rare, singleton variants may reflect recombination-mediated redistribution of variant repeats into otherwise canonical telomeric tracts. Conversely, the association of arbitrary-context TVRs with ALT-negative predictions may reflect differences in subtelomeric sequence composition rather than depletion of intratelomeric variants^59^. Thus, telomeric features recovered from routinely discarded sequencing reads provide a scalable means to infer ALT status across the clinical cohort.

### Cohort-wide prediction defines histology-specific ALT prevalence and reveals limitations of genotype-based inference

Because our classifier relies on sequencing-derived telomeric features, we applied it to the full MSK-IMPACT cohort of 78,709 tumors from 67,162 patients, classifying tumors with predicted probabilities ≥0.66 as ALT-positive, ≤0.33 as ALT-negative, and those between these thresholds as indeterminate. We evaluated classifier predictions using C-circle assays on an independent set of 223 tumors with wild-type *ATRX/DAXX, c*onfirming that predicted ALT-positive tumors exhibited significantly higher C-circle signals than *TERT*-activated tumors, at levels comparable to those with *ATRX/DAXX* loss (**Fig. S4A**). Across the cohort, 4.6% of patients (n = 3,070) were ALT-positive, 82.1% ALT-negative, and 13.3% indeterminate. Predicted prevalence varied more than 40-fold across cancer types, differing between and within organ systems (**Fig. 3A, Table S4**). Prevalence was highest in uterine sarcoma (42.1%), pancreatic neuroendocrine tumors (29.5%), soft tissue sarcoma (19.5%), and bone cancer (18.6%), followed by nervous system tumors (gliomas: 16.1%, PNS tumors: 15.3%). These estimates correlated closely with the largest functional survey, a telomere-specific FISH study of 6,110 tumors from 94 histologies^16^ (**Fig. S4B**), indicating that the classifier generalizes to a large, diverse cohort and supporting its use in downstream analyses. Prevalence also followed developmental lineage; mesenchymal, glial/CNS and neuroepithelial tumors had the highest predicted rates of ALT (all >10%), while epithelial, mesothelial and hematolymphoid malignancies had the lowest (1-2%, **Fig. S4C**).

**Figure 3.**
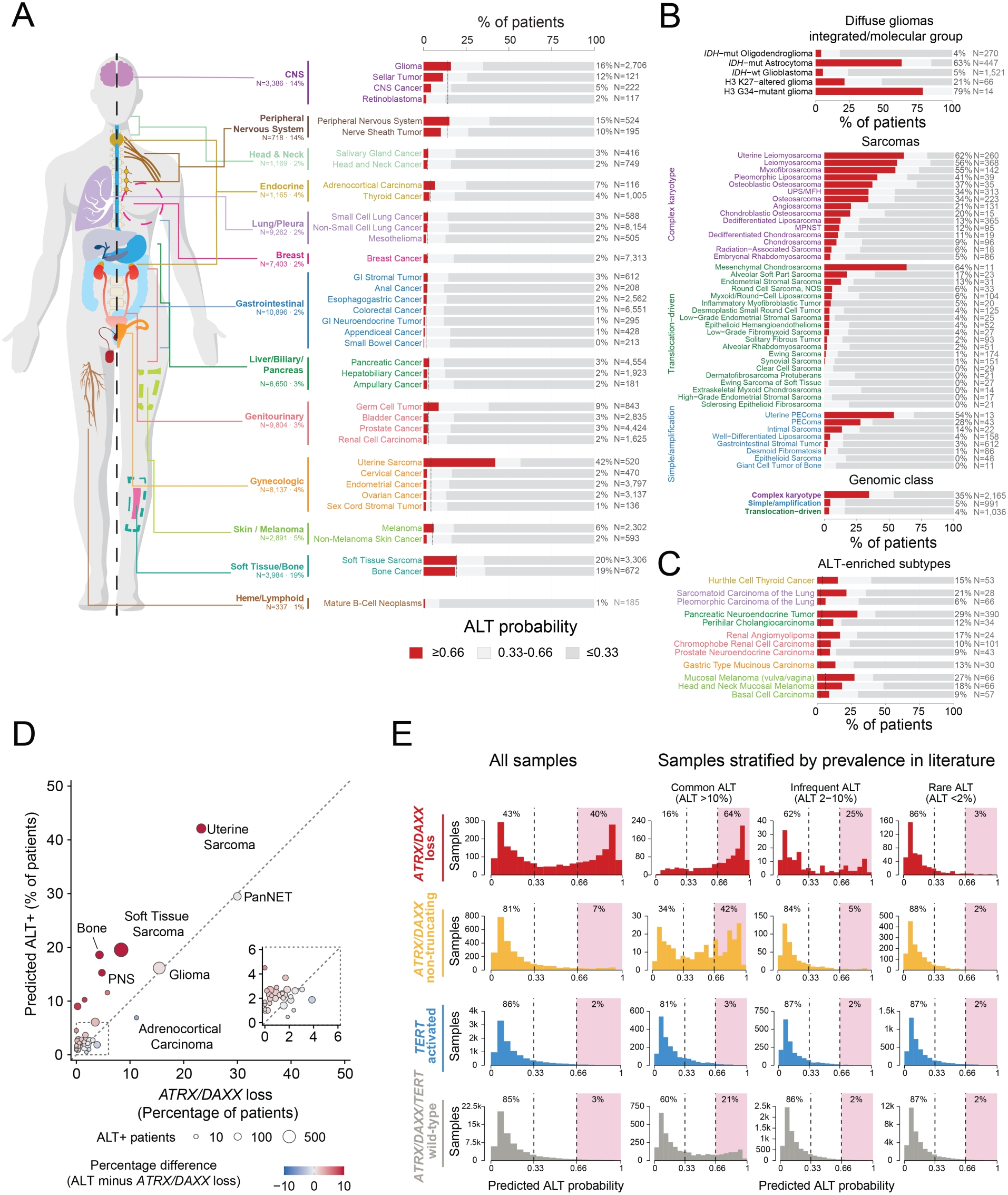
Pan-cancer ALT prediction recovers canonical histologic patterns and resolves subtype-level prevalence. **(A)** Predicted ALT probability across cohort shown as the percentage of patients falling into each category (ALT-positive [≥ 0.66], indeterminate [0.33-0.66], and ALT-negative [≤0.33]) across organ system and tumor types. The dotted line indicates the average predicted ALT positivity (≥ 0.66) for the organ system. **(B)** Predicted ALT prevalence across molecular glioma subtypes (top) and sarcoma subtypes (bottom) grouped by genomic class. **(C)** Subtypes with elevated predicted ALT prevalence within otherwise ALT-low cancer types, each shown alongside the prevalence of the parent cancer type. **(D)** Predicted ALT prevalence versus *ATRX/DAXX* loss prevalence across cancer types with at least 100 patients. Points above the diagonal denote cancer types in which predicted ALT exceeds what *ATRX/DAXX* loss would predict. **(E)** Distribution of predicted ALT probabilities stratified jointly by genotype and by reported ALT prevalence in literature. Rows depict genotypes: *ATRX*/*DAXX* loss, *ATRX*/*DAXX* non-truncating mutation, *TERT* activation, and wild-type for *ATRX/DAXX/TERT*. The leftmost column depicts all samples for each genotype, and the other columns depict samples assigned to literature-based ALT tiers: Common ALT (ALT prevalence >10%); Infrequent ALT (ALT prevalence 2-10%), and Rare ALT (< 2%). UPS/MFH: undifferentiated pleomorphic sarcoma/malignant fibrous histiocytoma; MPNST: malignant peripheral nerve sheath tumor; PEComa: perivascular epithelioid tumor.

These broad patterns masked substantial heterogeneity among individual tumor subtypes. Among diffuse gliomas, ALT was predicted in 63% of *IDH*-mutant astrocytoma but was rare in subtypes characterized by frequent *TERT* promoter mutations (**Fig. 3B**). Among H3-altered gliomas, ALT was nearly four-fold more common in G34- than in K27M-mutant tumors. Within sarcomas ALT prevalence was strongly associated with genomic complexity: ALT was an order of magnitude more prevalent in sarcomas with complex, unstable genomes than in those driven by a single translocation or amplification^60,61^ (**Fig. 3B**). Notably, two-thirds of ALT-positive complex-karyotype sarcomas lacked *ATRX/DAXX* alterations, indicating that canonical genotype alone does not capture this enrichment.

In total, we estimated ALT prevalence across 233 histologies represented by at least 20 patients each, drawn from 536 histologies in the cohort (**Table S5**). Most had not previously been evaluated using functional ALT assays (**Table S6**). High predicted ALT prevalence was observed in rare entities, including chordoma and uterine PEComa, frequently in the absence of *ATRX/DAXX* alterations. Conversely, within cancer types with low overall ALT prevalence, we identified histologic subsets with five- to tenfold enrichment, including mucosal melanoma and chromophobe renal cell carcinoma (**Fig. 3C**). These findings expand the spectrum of ALT-associated malignancies, including rare histologies that may represent previously unrecognized candidates for ALT-directed therapies.

Given these unexpected patterns, we systematically compared predicted ALT prevalence with the frequency of canonical telomere-maintenance alterations. Focusing on cancer types with >100 patients, ALT prevalence matched the frequency of *ATRX*/*DAXX* loss closely in gliomas and pancreatic neuroendocrine tumors. However, it exceeded *ATRX*/*DAXX* loss in 31 of 40 types, with the greatest disparity in bone cancer, peripheral nervous system tumors, soft tissue sarcoma, and uterine sarcoma (**Fig. 3D**). Incorporating non-truncating *ATRX/DAXX* alterations as additional genetic markers did not improve concordance, instead overestimating ALT prevalence across most epithelial carcinomas (**Fig. S4D**).

To investigate whether the association between genotype and ALT depends on tumor lineage, we stratified tumors by canonical telomere-maintenance genotype (*ATRX/DAXX* loss; non-truncating *ATRX/DAXX* mutation; *TERT* activation; or *ATRX/DAXX/TERT* wild-type) and by the reported frequency of ALT within their lineage (common, >10%; infrequent, 2-10%; rare, <2%, **Table S6, Fig. 3E**). *TERT*-activated tumors were overwhelmingly predicted ALT-negative across all lineages. By contrast, the association between *ATRX/DAXX* loss and ALT was strongly lineage-dependent, being most pronounced in ALT-permissive cancers but largely absent in epithelial carcinomas (**Fig. 3E**). Non-truncating missense variants, whose role in ALT remains unclear, also followed this same lineage-dependent gradient, suggesting that non-driver variants ordinarily dismissed by gene-level assessment can induce ALT in permissive lineages. Notably, approximately half of predicted ALT-positive tumors in ALT-permissive lineages lacked alteration in *ATRX, DAXX*, and *TERT* (**Fig. 3E**). Thus, the relationship between canonical genotype and ALT is strongly influenced by tumor lineage, with substantial discordance even in cancers where ALT is prevalent.

Among the rare tumors harboring both a *TERT* promoter hotspot mutation and a truncating *ATRX* mutation, only two were predicted ALT-positive (**Fig. S5A-D**), of which only one harbored a clonal ATRX truncation. In this tumor, we confirmed ATRX protein loss by immunohistochemistry, ALT-associated telomeric signals by ALT-CISH, and TERT mRNA expression by RNA FISH (**Fig. S5E-F**). Consistent with recent *in vitro* evidence^51^, these observations suggest that molecular features associated with ALT and TERT expression can coexist in human tumors, but that such cases are exceptionally rare.

### ALT-associated ATRX missense variants cluster within the helicase domains

Although non-truncating *ATRX/DAXX* variants are generally not considered definitive markers of ALT, a subset of tumors carrying these alterations was predicted as ALT-positive, particularly in ALT-associated histologies (**Fig. 3E, Fig. S6A**). We therefore asked whether ALT-associated missense variants preferentially affect specific regions of these proteins. Comparing the positional distributions of *ATRX* missense variants between predicted ALT-positive and ALT-negative tumors revealed three clusters within and adjacent to the helicase module in ALT-positive tumors, contrasting with a broader distribution across the protein in ALT-negative tumors (**Fig. 4A**). Both helicase domains of ATRX were enriched for ALT-associated missense variants, whereas no such enrichment was observed in the ADD, EZH2-interacting, or DAXX-interacting domains (**Fig. 4B**). Recent cryo-EM analysis revealed that the two helicase domains form an ATPase motor that engages nucleosomal DNA near its entry and exit sites^62^. Mapping ALT-associated variants onto this structure showed preferential localization within the folded cores of the helicase lobes rather than at DNA- or histone-contacting surfaces (**Fig. 4C**), suggesting that these substitutions may impair ATPase motor function or conformational coupling rather than directly disrupting substrate recognition^63^. Independent C-circle assays of tumors harboring ATRX helicase-domain missense variants provided additional evidence of ALT activity in this subset (**Fig. S6B**). *DAXX* missense variants did not exhibit comparable domain-level enrichment, but ALT-associated substitutions clustered within the tower helices that form the H3.3-recognition pocket (**Fig. S6C**). These positional patterns suggest that ALT-associated missense variants may preferentially disrupt complementary functions of the ATRX–DAXX complex: ATP-dependent chromatin remodeling by ATRX and H3.3 recognition by DAXX.

**Figure 4.**
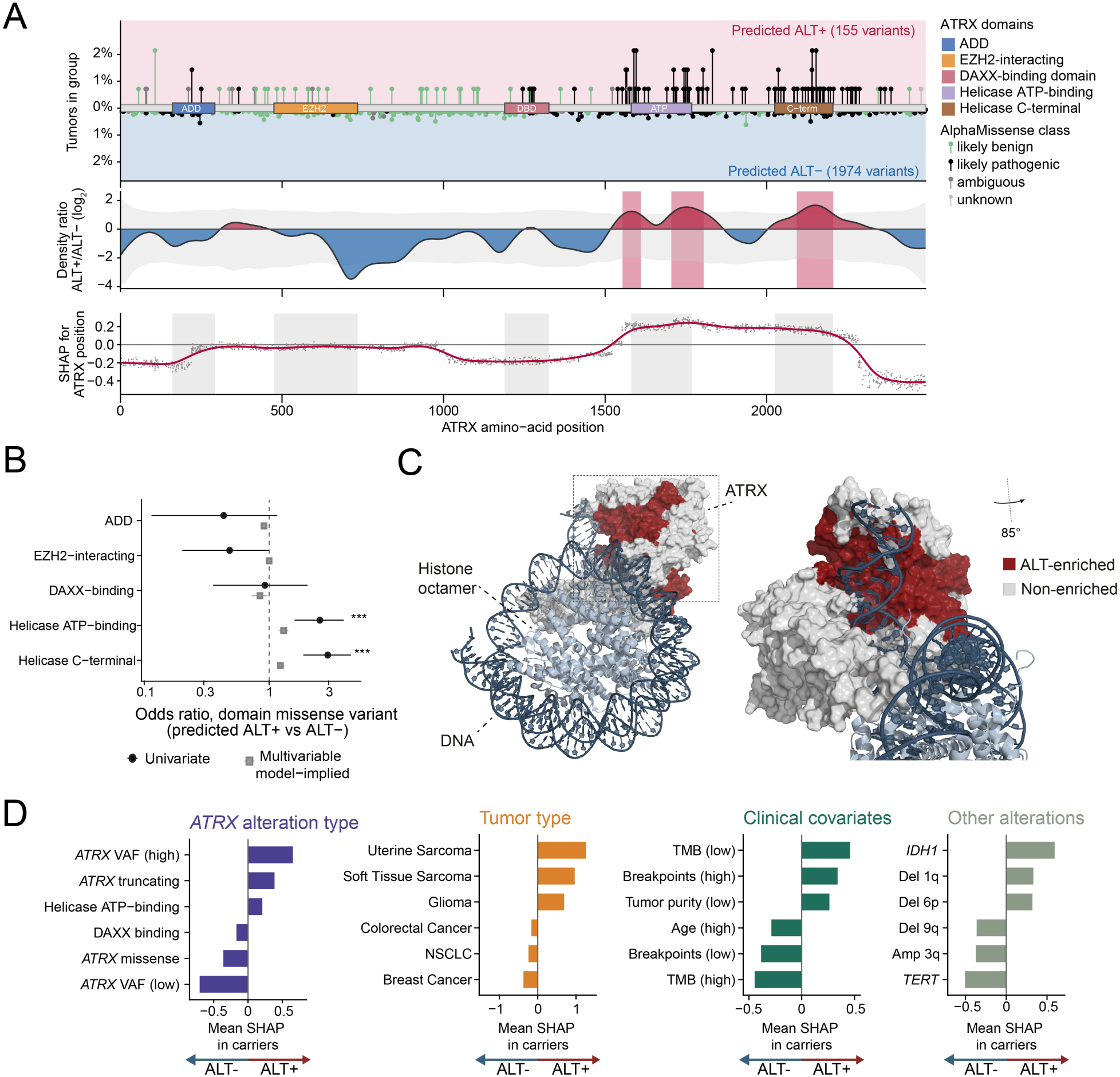
Diverse and non-canonical *ATRX* alterations underlie ALT. **(A)** *ATRX* missense variants by predicted ALT status. *Top*: lollipop plot of missense variants in predicted ALT-positive (top, red background) and ALT-negative (bottom, blue background) tumors, with lollipops colored by AlphaMissense class. Tumors with an *ATRX* missense variant accompanied by *ATRX/DAXX* truncating mutations, deep deletions, or structural variants were excluded. Lollipop height represents the percentage of *ATRX-*missense tumors in each group carrying a variant at that residue. *Middle*: log2 ratio of Gaussian kernel densities for ALT-positive over ALT-negative variant positions (σ = 40 aa). Light gray, 95% simultaneous permutation envelope, with ALT-enriched intervals exceeding this envelope highlighted in pink (see Methods). *Bottom:* SHAP value of ATRX protein position for each *ATRX-*missense tumor in the multivariable ATRX classifier (see Fig. S6D-E and Methods). Positive SHAP values push the classifier towards ALT-positive. Red line represents the Gaussian-weighted mean by residue (σ = 40 aa, as for the density ratio). Gray shading marks domains. **(B)** Odds ratios for *ATRX* missense variants in each domain in predicted ALT-positive vs ALT-negative tumors. Univariate: variant-level Fisher’s exact test with exact 95% CI (***, BH-adjusted q-value < 0.001). Multivariable model-implied: exponentiated difference in mean positional SHAP between missense tumors with a variant inside vs. outside the domain, using the classifier from Fig. S6D (95% CI from 2000 bootstrap resamples). **(C)** The ALT-enriched intervals (red, aa 1555-1609, 1705-1805, 2094-2205) are mapped to a cryo-EM structure of the ATRX ATPase (aa 1474-2255) engaged with an H3.3 nucleosome (PDB 9L06, 3.4 Å). The remainder of ATRX is in gray, histones in light blue and DNA in dark blue; residues 1901-1989, modeled as backbone without side chains or sequence assignment, are included in the gray remainder. *Right:* close-up, rotated 85 degrees about the vertical relative to the left panel. **(D)** Mean SHAP value among carriers of each feature using the multivariable *ATRX*-alteration classifier, by feature group, with the three largest positive and negative effects shown per group. Positive values push toward ALT-positive. Continuous features are split into top (“high”) and bottom (“low”) quartiles; *ATRX* mutation position is organized by domain. VAF: variant allele frequency; TMB: tumor mutational burden.

Given that many *ATRX*-altered tumors were predicted ALT-negative, we next asked whether variant position, together with tumor lineage and other genomic features, could distinguish ALT-associated *ATRX* mutations more broadly. We modeled predicted ALT status across 2,895 ATRX-altered tumors (731 positive, 2,164 negative) using a multivariable classifier, with *ATRX* alteration type and position, tumor lineage, clinical characteristics, and co-occurring genomic alterations as features, effectively distinguishing the two groups (**Fig. S6D-E**). Consistent with our positional analyses, missense variants within the ATP-binding and C-terminal helicase domains contributed to ALT-positive predictions, whereas variants elsewhere in ATRX were less informative (**Fig. 4A, B, D**). Other features revealed additional associations with predicted ALT status. *ATRX* variant allele fraction was a strong predictor of ALT status, with a median of 0.51 in ALT-positive tumors compared with 0.20 in ALT-negative tumors, potentially reflecting differences in mutation clonality or allelic imbalance (**Fig. 4D**). As expected, truncating *ATRX* alterations favored ALT-positive predictions, whereas missense variants, considered collectively, favored ALT-negative predictions. Tumor lineage also contributed, with sarcomas and gliomas associated with ALT positivity and carcinomas with ALT negativity. Similarly, *IDH1* mutations were positively associated with ALT, whereas *TERT* alterations showed the opposite association. Features of broad genomic instability, including elevated breakpoint burden, favored ALT-positive predictions. In contrast, tumor mutational burden (TMB) was lower in ALT-positive than ALT-negative tumors (median 4.1 versus 11.5 mutations/Mb) (**Fig. 4D**), potentially reflecting the accumulation of passenger *ATRX* mutations in hypermutated cancers. In summary, these findings indicate that mutation position, clonality, and tumor context provide information beyond mutation class alone, refining the interpretation of *ATRX* alterations in relation to ALT.

### ALT-positive tumors exhibit widespread genomic instability

To define the broader genomic landscape associated with ALT, we trained an interpretable model to predict ALT status from clinicogenomic features independent of telomeric sequencing information (**Fig. 5A)**. The model incorporated gene alterations, focal and arm-level copy number events, genomic instability metrics, and clinical covariates derived from MSK-IMPACT (**Fig. S7A**), using predictions from the telomeric classifier as reference labels. Despite the low prevalence of predicted ALT-positive tumors (4.7%), the model distinguished ALT-positive from ALT-negative cases, particularly in histologies where ALT is common (**Fig. S7B-C**). We then used SHAP values^64^ to identify features contributing most strongly to ALT predictions. Measures of genomic instability emerged as strong predictors, with elevated microsatellite instability scores, fraction of genome altered (FGA), and copy-number burden favoring ALT-positive predictions (**Fig. 5B**). To examine these relationships within individual cancer types, we compared ALT-positive and ALT-negative tumors across five ALT-enriched malignancies (soft tissue sarcomas, uterine sarcomas, osteosarcomas, pancreatic neuroendocrine tumors, and gliomas). ALT-positive tumors exhibited greater genome-wide copy-number disruption across all five cancer types, with higher FGA and increased numbers of copy-number segments (**Fig. 5C**). They also showed more extensive loss of heterozygosity and a higher frequency of whole-genome doubling (**Fig. S8A**). Measures of nucleotide-level instability were also increased: microsatellite instability scores were elevated in all five cancer types, and tumor mutational burden (TMB) was higher in four, with osteosarcoma as the only exception (**Fig. 5C**).

**Figure 5.**
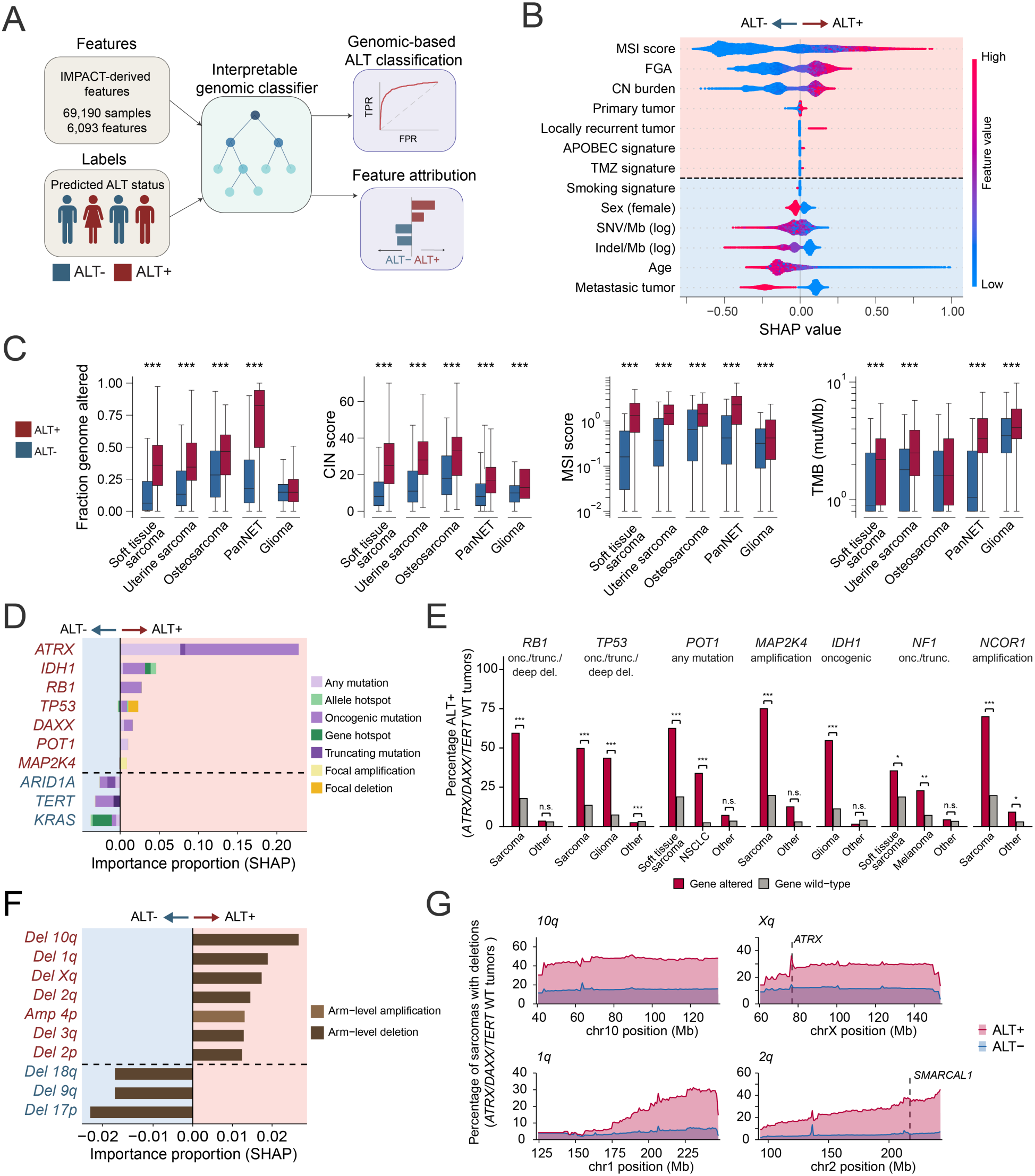
Novel genomic correlates of ALT. **(A)** Schematic of the interpretable genomic classifier. An XGBoost model was trained using 69,190 tumors to predict the telomeric classifier’s ALT calls from MSK-IMPACT-derived genomic and clinical features (see Methods). **(B)** SHAP beeswarm plots for genome instability, mutational signature, and clinical features. Positive SHAP values push the prediction toward ALT-positive. **(C)** Fraction genome altered (FGA), CIN score (number of contiguous gained or lost autosomal regions), MSI score (MSIsensor) and tumor mutational burden (TMB) in predicted ALT-positive (red) and ALT-negative (blue) tumors in five cancer types where ALT is common: soft tissue sarcoma, uterine sarcoma, osteosarcoma, pancreatic neuroendocrine tumor (PanNET) and glioma. Boxes show the median and interquartile range (whiskers 1.5× IQR). P-values are from a two-sided Mann–Whitney U test with Benjamini–Hochberg (BH) correction within each cancer type: *q < 0.05, **q < 0.01, ***q < 0.001. **(D)** Gene-level drivers of ALT. Normalized SHAP importance for the seven genes contributing most toward ALT-positive calls and the three contributing most toward ALT-negative calls, in all correctly classified tumors (2,075 ALT-positive, 55,042 ALT-negative). Bars are stacked by alteration type. **(E)** Percentage of *ATRX/DAXX/TERT* wild-type tumors predicted ALT-positive among gene-altered and gene-wild-type tumors, for the seven genes contributing most toward ALT-positive calls in wild-type tumors (Fig. S11A), within the histologies where each gene ranked highest and in all other tumors (Sarcomas: soft tissue sarcoma, uterine sarcoma, and bone cancer). P-values from two-sided Fisher’s exact test with BH correction across the 17 comparisons shown; n.s., not significant. Patients per each comparison: *RB1*, sarcoma n = 2,891, other n = 43,965; *TP53*, sarcoma n = 2,891, glioma n = 423, other n = 43,542; *POT1*, STS n = 2,131, *NSCLC* n = 5,877, other n = 38,848; *MAP2K4*, sarcoma n = 2,891, other n = 43,965; *IDH1*, glioma n = 423, other n = 46,433; *NF1*, STS n = 2,131, melanoma n = 665, other n = 44,060; *NCOR1*, sarcoma n = 2,891, other n = 43,965. **(F)** Arm-level copy-number drivers of ALT. Normalized SHAP importance of arm-level deletions and amplifications, as in (D). **(G)** Percentage of *ATRX/DAXX/TERT* wild-type ALT-positive (n = 654) and ALT-negative (n = 2,725) sarcomas (soft tissue sarcoma, uterine sarcoma, and bone cancer) with a copy-number loss (segment mean ≤ −0.2) in 1-Mb bins along 10q, Xq, 1q and 2q, the four arm-level losses contributing most toward ALT-positive calls in (F). Dashed lines mark *ATRX* (Xq) and *SMARCAL1* (2q). CN: copy number; FGA: fraction genome altered; CIN: chromosomal instability; MSI: microsatellite instability; SNV: single nucleotide variant; TMB: tumor mutational burden.

ALT-positive tumors also showed enrichment for clinically relevant markers of hypermutation. MSI-High status, high-TMB (≥10 mut/Mb), and mismatch repair deficiency are typically rare in these tumor types^54^, yet all three were more frequent among ALT-positive tumors (**Fig. S8B-D)**. Overall, 7.1% of ALT-positive tumors across these histologies harbored at least one of these features compared with 3.5% of ALT-negative tumors. Thus, a subset of ALT-positive tumors harbors genomic biomarkers relevant to immunotherapy, despite arising in cancer types where these features are uncommon. Importantly, these associations were not restricted to tumors with *ATRX* alterations, which can independently contribute to genomic instability^65,66^. Among tumors wild-type for *ATRX, DAXX*, and *TERT*, most measures of genomic instability remained elevated in ALT-positive tumors, with the exception of hypermutator phenotypes in gliomas (**Fig. S9**). Finally, to investigate the patterns of copy-number alterations associated with ALT, we decomposed allele-specific copy-number profiles into chromosomal instability (CIN) signatures^67^. The CIN signature CX3, associated with long-range copy-number alterations characteristic of homologous recombination deficiency (HRD), was consistently enriched in ALT-positive tumors across cancer types, whereas CX1, associated with whole-arm alterations linked to telomere attrition, was depleted (**Fig. S10**). The observed CX3 enrichment extends the recently reported association between ALT and HRD-like genomic scars in complex sarcomas^68^, while the reduction in CX1 points to a distinct pattern of chromosomal alterations in ALT-positive tumors. Whether these scars reflect functional HRD or predict sensitivity to PARP inhibitors remains to be determined. Together, these findings establish a broad association between ALT and genomic instability, encompassing chromosomal alterations, nucleotide-level instability, and HRD-associated genomic scars. These features persist beyond canonical ATRX/DAXX alterations and nominate potential therapeutic vulnerabilities for further investigation.

### Genomic alterations associated with ALT beyond *ATRX* and *DAXX* loss

We next investigated the clinicogenomic model for gene- and arm-level alterations associated with ALT. As expected, *ATRX* and *DAXX* emerged as strong predictors of ALT, recapitulating their established association with ALT using genomic features alone **(Fig. 5D**). Beyond these canonical regulators, alterations in *IDH1, RB1, TP53, and POT1* were also strongly associated with ALT. Conversely, *TERT* and *KRAS* alterations were associated with ALT-negative tumors, consistent with their enrichment in telomerase-associated and epithelial tumor contexts, respectively. To identify genomic alterations associated with ALT in the absence of canonical telomere-maintenance gene mutations, we repeated the analysis in tumors wild-type for *ATRX, DAXX*, and *TERT* (**Fig. S11A**). Within this wild-type cohort, *RB1* alterations had the strongest association with ALT, followed by *TP53, POT1, MAP2K4, IDH1, NF1* and *NCOR1. RB1* inactivating alterations were enriched in wild-type predicted-ALT tumors across soft tissue sarcomas, osteosarcomas, and uterine sarcomas (**Fig. 5E**), nominating RB1 loss as a candidate genetic determinant of ALT in sarcoma lineages.

Arm-level copy-number analysis revealed additional differences, with losses of 10q, 1q, Xq, and 2q associated with ALT-positive tumors (**Fig. 5F, Fig. S11B**). Among *ATRX/DAXX/TERT* wild-type sarcomas, losses along all four arms were more frequent in ALT-positive tumors (**Fig. 5G**). Notably, Xq and 2q harbor *ATRX* and *SMARCAL1*, respectively, raising the possibility that copy-number alterations affecting these genes contribute to ALT in tumors without detectable sequence mutations or focal deletions. These findings expand the genetic landscape associated with ALT beyond canonical *ATRX/DAXX* alterations and nominate additional candidate regulators for functional investigation.

### ALT is associated with lineage-dependent survival and metastatic progression

We next leveraged the scale and clinical annotation of our cohort to investigate the prognostic significance of ALT across cancer types. In glioma, ALT was associated with markedly improved overall survival **(Fig. 6A)**, consistent with its enrichment in *IDH*-mutant, *ATRX*-deficient astrocytomas, which have more favorable outcomes than *IDH*-wild-type gliomas^69,70^. In contrast, patients with predicted ALT-positive uterine sarcomas had significantly worse overall survival (**Fig. 6B**), consistent with previous studies^71^. Across 16 histologies, the association between ALT and survival varied substantially, with favorable outcomes in astrocytoma, osteosarcoma, and pancreatic neuroendocrine tumors, but adverse outcomes in uterine leiomyosarcoma (**Fig. 6C**). Importantly, these associations were not fully captured by *ATRX/DAXX* genotype. In uterine sarcomas and *IDH*-mutant gliomas, ALT-positive tumors had similar outcomes irrespective of *ATRX/DAXX* status (**Fig. S12A-B**). In osteosarcoma, most predicted ALT-positive tumors lacked *ATRX/DAXX* loss (49/63), and ALT was associated with modestly improved overall survival, whereas *ATRX/DAXX* loss was associated with substantially worse outcomes (**Fig. 6D-E**). Thus, ALT status and canonical *ATRX/DAXX* genotype can capture distinct, and in some contexts opposing, prognostic associations.

**Figure 6.**
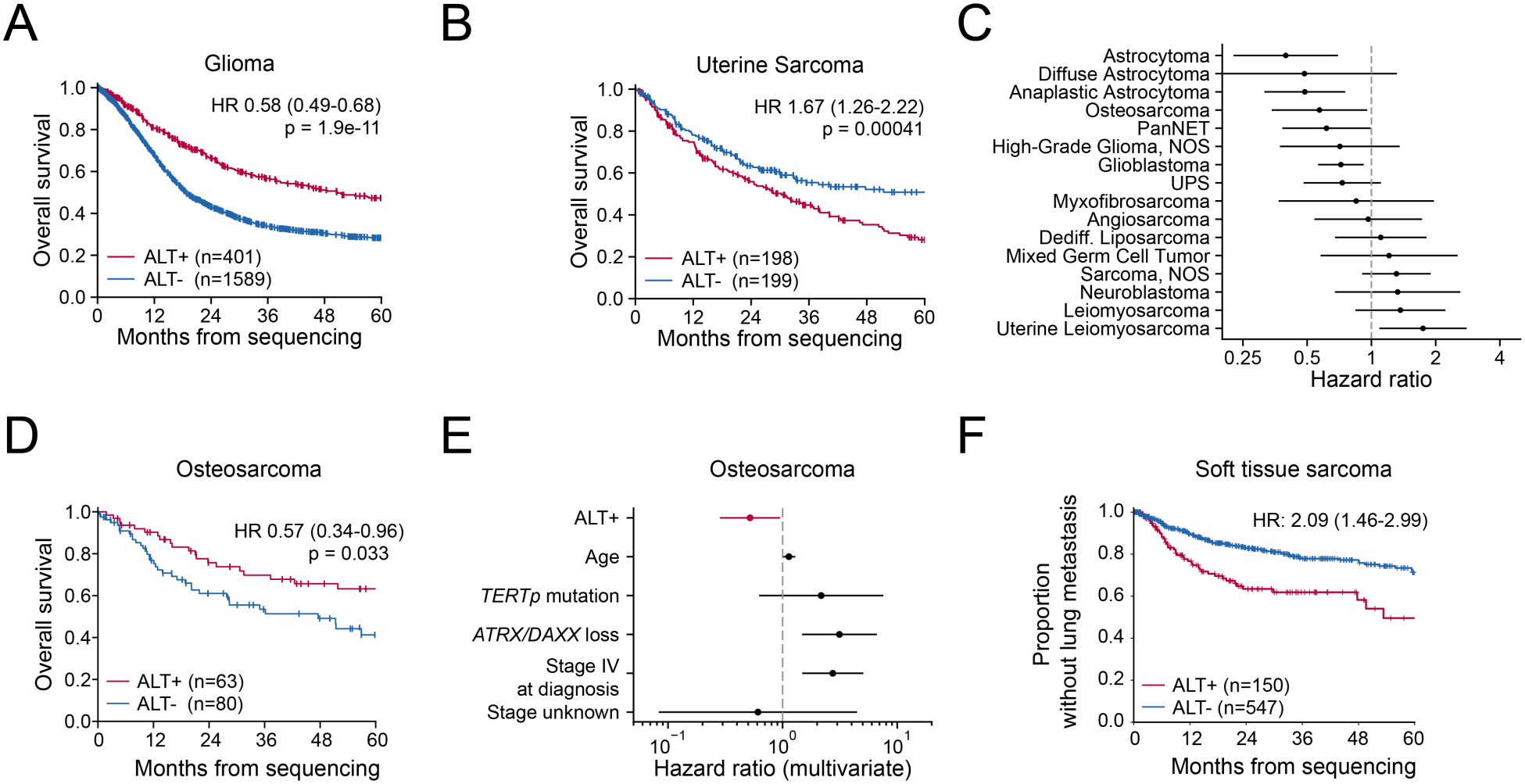
Clinical associations of ALT revealed from ALT predictions across MSK-IMPACT. **(A, B)** Kaplan–Meier estimates for overall survival from MSK-IMPACT sequencing, stratified by ALT status in glioma (A) and uterine sarcoma (B). Hazard ratios (HR, ALT-positive versus ALT-negative) with 95% CIs and p-values are from univariable Cox regression. Ticks = censored patients. **(C)** Univariate Cox HRs (95% CI) for overall survival, ALT-positive versus ALT-negative, within specific histologies (min. 20 ALT-positive patients, min. 10% ALT-positive, min. 10 patients and 5 deaths in each arm). **(D)** Overall survival in osteosarcoma, stratified by predicted ALT status. **(E)** Multivariable Cox model including ALT status, age at sequencing, *TERT* promoter mutation, *ATRX/DAXX* loss, and stage at diagnosis (IV, or unknown, versus I–III). Points are HRs and bars are 95% CIs. **(F)** Lung-metastasis-free survival in soft tissue sarcoma among patients with no metastatic disease at sequencing. Univariate Cox HR (95% CI) is shown.

The MSK-IMPACT cohort also includes longitudinal clinical annotations extracted from clinical encounters, radiology reports, and pathology records using natural language processing (NLP)^72^. We used these annotations to investigate the relationship between ALT status, metastatic disease, and cancer cachexia^73^ in three ALT-enriched malignancies: uterine sarcoma, pancreatic neuroendocrine tumors, and soft tissue sarcoma (**Fig. S12C-E**). In uterine sarcoma, ALT-positive tumors were associated with greater metastatic burden, increased lung and pleural involvement, and a higher frequency of cachexia. In contrast, ALT-positive pancreatic neuroendocrine tumors were more likely to be metastatic but exhibited fewer involved organ sites, lower rates of lung, bone, and brain metastases, and less frequent cachexia. In soft tissue sarcoma, metastatic burden and organ distribution were largely unchanged, although ALT-positive tumors showed a trend toward a higher frequency of metastatic disease. To determine whether ALT status was associated with subsequent metastatic progression, we examined the development of new metastatic lesions after initial sequencing. Among patients with soft tissue sarcoma who were metastasis-free at initial sequencing, those with predicted ALT-positive tumors developed subsequent lung metastases earlier than with predicted ALT-negative tumors (**Fig. 6F**). This association persisted when the analysis was extended to all patients with soft tissue sarcoma who lacked lung metastases at sequencing, regardless of initial metastases at other sites (**Fig. S12F**). In uterine sarcoma, predicted ALT-positive tumors were similarly associated with earlier lung and pleural involvement (**Fig. S12G-I**). Together, these findings reveal distinct, lineage-dependent associations between ALT, patient survival, and metastatic progression that are not fully captured by *ATRX/DAXX* genotype. They support the prospective evaluation of ALT as a biomarker for risk stratification and disease progression across cancer types.

## Discussion

Studying ALT in large-scale cancer cohorts has remained challenging due to the need for specialized functional assays^15,16,23^, and the unreliability of *ATRX/DAXX* loss as a surrogate marker^44,74^. Here, we developed a machine-learning classifier trained on C-circle measurements to identify ALT-associated telomere signatures in off-target reads from routine clinical sequencing. Applied to 78,709 tumors profiled by MSK-IMPACT, this approach enabled a comprehensive pan-cancer ALT atlas without additional tissue collection or functional testing. Predicted ALT prevalence recapitulated established enrichment in mesenchymal, glial, and neuroendocrine tumors while identifying previously undercharacterized ALT-enriched histologies, including Hürthle cell carcinoma, chordoma, and sarcomatoid lung carcinoma. We also uncovered substantial heterogeneity within cancer types, including ALT enrichment in chromophobe renal cell carcinoma and mucosal melanoma. Importantly, genotype alone poorly predicted ALT: 64% of *ATRX/DAXX*-truncated tumors in canonical ALT histologies were ALT-positive, compared with only 3% in ALT-rare histologies. Conversely, up to 20% of *ATRX/DAXX/TERT*-wild-type tumors in canonical histologies were predicted as ALT-positive. Thus, ALT classification based on functional signatures expands the spectrum of tumors that could be considered for ALT-directed therapies beyond those identified by conventional histologic or genetic markers. We identified a subset of predicted ALT-positive tumors with missense variants in *ATRX* and *DAXX*. In *ATRX*, these ALT-associated variants are clustered in the two helicase domains. Structural mapping suggests that these substitutions may compromise ATPase motor function or conformational stability rather than directly disrupting nucleosome interactions. ALT-associated *DAXX* missense variants also showed positional clustering, concentrating in the pocket responsible for H3.3 recognition specificity. Disruption in specific functions of the ATRX-DAXX-H3.3 chromatin remodeling complex beyond truncating alterations may thus contribute to ALT activation. These findings also provide a basis for prioritizing potentially functional variants among the large number of *ATRX/DAXX* variants of uncertain significance.

While *ATRX/DAXX* loss remained the strongest genetic association with predicted ALT status, many ALT-positive tumors lacked these alterations. Among these, *RB1* loss in sarcomas emerged as the strongest correlate with ALT. Previous studies have shown that loss of RB-family proteins can induce telomere elongation without activating telomerase^75^, reduce telomeric H4K20 trimethylation^76^, and lead to telomeric chromatin decondensation^77^. RB1 and ATRX may therefore converge on the regulation of a chromatin environment permissive for ALT-associated recombination. Other ALT-associated genes included *POT1, TP53, MAP2K4, IDH1*, and *NF1*. Of these, *POT1* has an established role in telomere protection, and its deficiency can promote aberrant homologous recombination at telomeres^78^. These findings nominate additional genetic pathways for investigating the regulation of ALT beyond canonical *ATRX/DAXX* loss. Genetic correlates of ALT may represent both potential drug targets and pathways through which ALT-directed therapies may be evaded and thus require further investigation.

ALT-positive tumors exhibited increased genomic instability at both chromosomal and nucleotide levels across multiple cancer types, an association that persisted in tumors lacking *ATRX/DAXX* alterations. ALT positivity was also associated with higher rates of homologous recombination deficiency (HRD)-like scars in multiple cancer types. The presence of HRD-like scars in tumors that rely on recombination-dependent telomere maintenance is intriguing and echoes recent observations in complex sarcomas^68^. One explanation is that break-induced replication at telomeres generates large-scale copy-number changes that mimic HRD scars without the underlying repair deficiency. Whether these genomic scars predict therapeutic vulnerabilities remains unclear, although recent evidence of hypersensitivity to PARP inhibitor combinations in ALT-positive, H3G34R-mutant gliomas raises this possibility^79^. In parallel, ALT-positive tumors in several cancer types were more often microsatellite unstable, hypermutated, or mismatch-repair-deficient, phenotypes associated with benefit from immune checkpoint blockade^80-83^.

The scale of the MSK-IMPACT cohort, together with its extensive longitudinal clinical annotations, allowed us to examine the clinical associations of ALT across diverse cancer types. Consistent with observations in smaller cohorts, the prognostic significance of ALT varied by tumor type. Notably, ALT status captured survival associations not explained by *ATRX/DAXX* genotype alone, most strikingly in osteosarcoma, where ALT positivity and *ATRX/DAXX* loss showed opposing associations with survival. These differences also extended to metastatic progression and disease burden. ALT-positive uterine sarcomas showed greater lung and pleural involvement and more frequent cachexia, while ALT-positive soft tissue sarcomas developed lung metastases earlier. In contrast, ALT-positive pancreatic neuroendocrine tumors were more frequently metastatic but had fewer involved organ sites and less frequent cachexia. These findings underscore the importance of tumor lineage and clinical context when interpreting the prognostic significance of ALT and warrant further follow-up in external cohorts.

By enabling ALT inference from routinely collected clinical sequencing data, our approach establishes a scalable framework for investigating ALT as a distinct tumor phenotype across cancers. Beyond defining its prevalence, this resource enables systematic investigation of the genetic determinants, genomic consequences, and clinical associations of ALT. As ALT-directed therapies advance, this framework could also facilitate phenotype-based patient selection for clinical trials, extending beyond the limitations of canonical genetic markers.

## Limitations

Our study has several limitations. First, although our cohort is large, sample sizes vary substantially across tumor types, limiting conclusions about ALT in rarer histologies. Second, our classifier relies on signals from a limited number of off-target reads, which may be insufficient to detect ALT in some patients. Whole-genome sequencing data, though not routine in the clinic, may provide greater sensitivity for ALT detection when available^39,47,48^. Third, C-circle activity measured in clinical FFPE samples is an imperfect surrogate for ALT, introducing uncertainty into classifier training. To mitigate this limitation, we selected high-confidence ALT-positive and ALT-negative tumors based on both C-circle activity and genotype when training the model.

However, this approach may limit classifier performance in tumors with intermediate ALT activity. Finally, our analyses are constrained by the available genomic and clinical data. For predicted ALT-positive tumors that were *ATRX/DAXX*-wild-type, our ability to identify ALT-associated alterations was limited to genes included on the targeted sequencing panel. The clinical associations were based on retrospective data and include annotations derived from natural language processing of clinical records. These annotations are highly accurate when assessed in aggregate^72^, but may be imperfect for specific labels. Prospective studies with standardized clinical endpoints will be important to establish the prognostic utility of ALT. Further application of our classifier to other clinical sequencing datasets, as well as deeper, multimodal profiling of ALT-positive tumors, is warranted to validate and extend the translational relevance of these associations.

## Data Availability

All data produced in the present study are available upon reasonable request to the authors.

## Funding

B.D. is supported by the National Cancer Institute (NCI) K08 CA308856 and K12 CA184746 and ASTRO Residents/Fellows in Radiation Oncology Seed Grant. D.K. is supported by NSF GRF 227260-01 and NIH T32 5T32GM132083-02. B.W. is supported in part by Cycle for Survival, Breast Cancer Research Foundation, and NIH/NCI P50CA247749 grants. This work was supported by the MSK Functional Genomics Initiative and the NIH SPORE in Soft Tissue Sarcoma (P50CA217694) and The Sarcoma Center at Memorial Sloan Kettering Cancer Center. Core facilities were supported by the NCI Cancer Center Support Grant (P30CA008748) and the Center for Molecular Oncology.

## Acknowledgments

We thank members of the Sfeir and Morris labs for commenting on the manuscript and discussions; W. Kang, M. Tipping and members of the Molecular Cytology Core for histology support; U. Bhanot, I. Linkov and members of the Tissue Division and Pathology Core Facility for tissue processing and IHC support; R. Huq and other members of the Center for Molecular Oncology and the Integrated Genomics Operation for sample acquisition, organization and quality control; F. Sanchez-Vega for help with anatomical body-map illustration; members of the MSK Molecular Diagnostics and Cancer Data Science Initiative for generating, analyzing and curating the clinical MSK-IMPACT data used in this study; and the MSK High Performance Computing group for computing resources.

## Author Contributions

Conceptualization, J.R.-F., A.S., Q.M., and B.D.; methodology, H.S., D.K., S.C., L.M., M.D., J.B.H., P.S., J.R.-F., J.C.-Z., A.S., Q.M., and B.D.; investigation, H.S. and B.D. with help from D.K., M.R., Y.Z., O.E., S.C., L.M., M.D., J.B.H., and P.S.; funding acquisition, J.R.-F., A.S., Q.M., and B.D.; project administration, J.R.-F., B.W., A.S., Q.M., and B.D.; supervision, J.R.-F., B.W., A.S., Q.M., and B.D.; writing – original draft, H.S., A.S., Q.M., and B.D.; writing – review and editing, all authors.

## Declaration of Interests

Agnel Sfeir is a co-founder, consultant, and shareholder of Repare Therapeutics. Jorge Reis-Filho is a former employee of AstraZeneca and currently serves as an advisor to the company. Britta Weigelt reports research grants from Repare Therapeutics and SAGA Diagnostics paid to the institution. Angela Rose Brannon has intellectual property in SOPHiA Genetics.

## Methods

### MSK-IMPACT ALT study cohort

We assembled a cohort of 78,709 tumor biopsies from 67,162 patients that were collected and sequenced as part of routine clinical care using the MSK-IMPACT platform between 2015 and 2024. All patients provided written informed consent for somatic mutation profiling in a CLIA-compliant laboratory and for enrollment on a research protocol approved by the Memorial Sloan Kettering Cancer Center (MSKCC) Institutional Review Board (NCT01775072, IRB #12-245). Genomic DNA from formalin-fixed paraffin-embedded (FFPE) tumors and matched normals were sequenced to high depth (targeted median coverage >500x) using a panel of 341-505 genes. Somatic mutation calls for point mutations, small indels, focal gene copy number alterations, and structural rearrangements were called against matched normal samples using a clinically validated pipeline^52^. The cohort spanned 81 tumor types and 536 detailed histologies. To compare to the TCGA cohort, clinical data for studies included in the TCGA pan-cancer cohort^84^ was downloaded from cbioportal^85,86^ (https://www.cbioportal.org/). Since cancer type nomenclature differs between IMPACT and TCGA, histology overlap was assessed based on OncoTree codes^87^. We manually matched a small number of codes when TCGA study descriptions indicated a subtype not annotated with the same OncoTree code.

### Assigning genotype to MSK-IMPACT and TCGA samples

We assigned telomere maintenance mechanism-relevant genotypes to each sample using somatic mutation calls for *ATRX, DAXX* and *TERT* genes, included in the MSK-IMPACT panel. *ATRX* or *DAXX* loss was defined as any of the following: a truncating mutation (nonsense, frameshift, canonical splice-site, start-loss or stop-loss), homozygous deletion, or structural rearrangement with a breakpoint in the gene. Non-truncating mutations (missense, in-frame or splice region) were recorded as a separate class. *TERT* activation was defined as any of the following: a *TERT* promoter (*TERTp*) mutation, which is profiled in IMPACT, a *TERT* focal amplification, or a rearrangement with a breakpoint within the *TERT* promoter (up to 2 kb upstream of the *TERT* TSS). Each IMPACT sample was then placed into a mutually exclusive category: (a) *ATRX/DAXX l*oss (b) *ATRX/DAXX* non-truncating mutation only, (c) *TERT* activated, (d) both *TERT* activation and ATRX/DAXX alteration (loss or non-truncating), and (e) Neither. For the TCGA cohort, samples were classified into the same categories as above using calls made from WES data in the TCGA Pan-Cancer release accessed via cbioportal. Additional *TERTp* mutation annotations were used when available for individual TCGA studies (https://www.cbioportal.org/), and through previously published analysis of WGS data from TCGA^88^. Sample-level genotypes were converted into patient-level genotypes for Figure 1, by pooling all tumors for a given patient: a patient was classified as having an *ATRX/DAXX* loss, non-truncating mutation, or *TERT* activation if any of their tumors contained these alterations. For pan-cancer prevalence shown in Figure 1, each patient was counted once. For prevalence by cancer type, a patient’s tumors were pooled within each cancer type. Patients classified as having both *TERT* activation and *ATRX/DAXX* loss/non-truncating mutation typically contained these in the same tumor (748 out of 773 patients), but for 25 patients, these alterations were found in different tumor samples. These cases are classified in the “both” category for Figure 1D. The “Neither” class included samples with *ATRX/DAXX/TERT* alterations not thought to play a role in telomere maintenance, such as amplifications in *ATRX* and *DAXX* and coding mutations or truncating rearrangements in *TERT*.

### Assigning lineage categories to histologies

Each OncoTree type was mapped to an ICD-O-3 morphology code, which was used to identify broad SEER histology groups. These groups were then collapsed to lineage categories: epithelial, mesenchymal, glial and other CNS, neuroendocrine, melanocytic, neuroepithelial, mesothelial, germ cell and gonadal stromal, hematolymphoid, and unspecified. OncoTree types with fewer than 20 patients or no ICD morphology were not classified.

### C-circle assay and quantification

The C-circle assay was based on the protocol previously described by Henson et al.^27^ Genomic DNA was extracted from FFPE material from tumors previously sequenced by MSK-IMPACT and quantified by Qubit dsDNA HS assay. Samples with less than 30 ng of DNA were excluded. Genomic DNA (30-50 ng) was incubated with or without φ29 DNA polymerase for rolling circle amplification for 8 hours at 30 degrees Celsius in buffer containing 1X φ29 buffer (NEB), 4 mM DTT, 4 ug/ml BSA, 0.1% Tween-20, 2 mM each dNTP, followed by inactivation at 65 degrees Celsius for 20 minutes. Products were dot-blotted onto a positively-charged nylon membrane (Hybond-N+, Amersham) and hybridized with a 5’-IRD-800-labeled (CCCTAA)_3_ telomeric probe overnight at 37 degrees Celsius. Signal was detected on a LiCor Odyssey CLx and the signal was quantified using LiCor Image Studio from paired φ29-polymerase-positive (φ+) and φ29-negative (φ−) reactions. HeLa (ALT-negative) and U2OS (ALT-positive) DNA were included as negative and positive controls, respectively. For each of the tested tumors, two quantities were computed after subtracting background: a raw increase in signal (φ+ - φ−) and an enrichment ratio (φ+/φ−).

### On-target and off-target read counts

Read composition for on-target, off-target and unmapped reads were profiled for tumors and normal BAM files sequenced using MSK-IMPACT using samtools^89^ and bedtools^90^. Reads were classified as follows- on-target: primary chromosome (chr1-22, X,Y) reads with MAPQ>=20 overlapping the panel target intervals; off-target: primary chromosome reads with MAPQ>=20 falling outside the panel target intervals, and low MAPQ/unmapped: reads with MAPQ<20 or unmapped.

### Detecting ALT from off-target telomeric reads

Telomeric reads were extracted from tumor and patient-matched normal BAM files for MSK-IMPACT samples in the cohort using TelomereHunter^59^ (v1.1.0) with default parameters. Under these defaults, reads are retained as telomeric when they contain at least 6 instances of a telomeric hexamer per 100 bp of read length and are classified as intratelomeric when unmapped or mapped with quality below 8. Telomeric content reported by TelomereHunter is computed as the total number of intratelomeric reads per million GC matched (48-52%) reads. Telomere variant repeat (TVR) frequencies were quantified as arbitrary context, and singleton counts as reported by TelomereHunter, with additional quantification of the TTAGGG canonical repeat.

A supervised classifier was trained to predict C-circle-defined ALT status from these off-target telomeric features: tumor telomeric content (TC), and relative (log_2_ T/N) TC, tumor and relative TTAGGG, and tumor singleton and arbitrary context for ten variant hexamers (TCAGGG, TGAGGG, TTGGGG, TTCGGG, TTTGGG, GTAGGG, CTAGGG, TAAGGG, ATAGGG, CATGGG). Training labels came from the subset of C-circle assayed tumors where ALT status could be assigned without ambiguity. The 100 *ATRX/DAXX* loss tumors with the highest C-circle signal (all above the HeLa controls) were assigned ALT-positive labels, and the 100 *TERT*-activated tumors and 100 *ATRX/DAXX/TERT* wildtype tumors with the lowest C-circle signal in their groups were assigned ALT-negative labels. The labeled set thus consisted of 100 positive and 200 negative samples. These 300 tumors were split into five stratified folds. For each fold, a random forest model was trained on the remaining four folds and assessed on held-out folds. Random forest models were calibrated using Platt scaling on the out-of-bag samples. Performance was assessed for predictions on the held-out folds, pooled to compute AUROC and AUPRC. 95% CIs for ROC and PRC curves were computed using 2000 bootstrap resamples of pooled predictions. Feature contributions were estimated with TreeSHAP on each fold model, computed for held-out tumors. 95% CIs for PPV and NPV were computed using Clopper-Pearson intervals.

### Cohort wide assessment of ALT prevalence

For deployment on the entire MSK-IMPACT cohort (n = 78,709 tumors), each of the five fold-specific, calibrated models was applied to every tumor in the cohort, and the arithmetic mean of the five calibrated probabilities was used as the final ALT-probability. For calculating ALT prevalence, tumors with an ALT-probability ≥ 0.66 were designated ALT-positive and those with probability ≤0.33 were designated ALT-negative, with tumors between 0.33-0.66 labeled indeterminate. For patient-level ALT estimates, multi-sample patients were pooled similar to ATRX/DAXX prevalence calculations, i.e., each patient was assigned the highest ALT probability among their tumors within a given cancer type (or histology), which was then used for ALT-positive/negative/indeterminate classification. ALT prevalence estimates in Fig. 3 were defined as the percentage of all patients within that cancer type or histology (incl. indeterminate) predicted to be ALT-positive. Cancer types with at least 100 patients were shown for the organ system anatomical map.

### Subtype specific analysis for gliomas, sarcomas and ALT-enriched subtypes

Gliomas were assigned to molecular classes^91,92^ using somatic mutation, discrete copy-number calls, and FACETS^93^ allele-specific copy number calls from MSK-IMPACT data, similar to previous studies^94^. Specifically, tumors were assigned to the following groups:

1. Diffuse midline glioma, H3 K27-altered: defined as presence of a K27M mutation in *H3F3A, HIST1H3B*, o*r HIST1H3C*.
2. Diffuse hemispheric glioma, H3 G34-mutant: defined as presence of a G34R/V mutation in *H3F3A*.
3. *IDH*-mutant glioma: defined as presence of an IDH1 R132 or IDH2 R172 mutation. IDH-mutant gliomas were split on 1p/19q codeletion, calculated from MSK-IMPACT FACETS data as previously reported^94^. Codeleted tumors were classified as Oligodendroglioma, *IDH*-mutant and 1p/19q-codeleted, and those without the codeletion as Astrocytoma, *IDH*-mutant.
4. Glioblastoma, *IDH*-wild-type: defined as *IDH*-wild-type tumors with glioblastoma histology, or with diffuse astrocytic histology and a *TERT* promoter mutation, *EGFR* amplification, or gain of chromosome 7 with loss of chromosome 10 based on FACETS data.

Sarcoma histologies were grouped into three genomic classes: translocation-driven^61^, complex karyotype^23^, or simple/amplification-driven sarcomas (remaining sarcomas with simple driver events^60^), based on categorizations used in previous sarcoma studies. For identifying histologies with elevated ALT prevalence within ALT-low cancer types, histologies with at least 20 patients were compared to their parent cancer type. Parent cancer types with high overall ALT prevalence (10% or more), and CUP, were excluded. Histologies shown had ALT-prevalence at least 2.5-fold that of its parent cancer types, and at least 4 ALT-positive patients, with patients pooled as described above.

### Comparison of prevalence estimates with existing literature

For comparison with Heaphy et al.^16^, each of the 94 histologies in the Heaphy study was mapped to the relevant OncoTree code in the MSK-IMPACT cohort. Histologies without an unambiguous match, and those with fewer than 20 tumors in either cohort (Heaphy or MSK-IMPACT) were excluded. 57 retained subtypes were pooled at the cancer type level (n = 31 tumor types), with their predicted prevalence estimates adjusted for matching composition between the two cohorts.

For the genotype-prevalence decompositions in Fig. 3E, additional information from literature for ALT prevalence was compiled using a comprehensive curated survey of 110 studies that performed functional testing (using Telomere FISH, CCA, APBs or TRF analysis) of ALT in any cancer histology included in the cohort. This survey was used to assign 128 histologies to a literature-based prevalence tier, i.e., Common ALT (>10%), Infrequent ALT (2-10%) and Rare ALT (<2%) categories.

### ATRX immunohistochemistry

Five-micron FFPE sections were deparaffinized, subjected to heated citrate antigen retrieval, and immunolabeled for ATRX (rabbit polyclonal HPA001906, Sigma-Aldrich) on a Ventana BenchMark XT autostainer with the biotin-free OptiView DAB IHC Detection Kit (Ventana Medical Systems). Loss of nuclear ATRX in tumor cells was scored as ATRX loss. Retained staining in admixed non-neoplastic cells served as an internal positive control.

### Telomere-specific chromogenic in situ hybridization (ALT CISH) and TERT mRNA fluorescence in situ hybridization

The ALT-CISH and TERT mRNA FISH assays were performed as recently described^95,96^. For ALT CISH, five-micron FFPE sections were processed on a Leica BOND-III autostainer with BOND Epitope Retrieval Buffer 2 (95 °C, 5 min), enzymatic protease (40°C, 5 min) and H_2_O_2_, followed by RNAscope hybridization (120 min, 42°C) with the ready-to-use telomere probe TELO-01zz (#514038, Advanced Cell Diagnostics), serial RNAscope DAB-HRP amplification, BOND Polymer Refine Detection and hematoxylin counterstain. Large, ultrabright intranuclear telomere foci in ≥1% of neoplastic nuclei were scored as ALT-positive.

For *TERT* mRNA FISH, FFPE sections were stained on a Leica BOND-III autostainer using the Hs-TERT-O1 probe (#481968, Advanced Cell Diagnostics) and RNAscope fluorescent detection (RNAscope Multiplex Fluorescent Reagent Kit v2, #323100, Advanced Cell Diagnostics), with protease pre-treatment and heat-induced epitope retrieval (95°C, 15 min), probe hybridization for 2 h at 40°C. *TERT* signal was developed with the green fluorophore and sections were counterstained with DAPI.

### *ATRX* and *DAXX* missense variant position and structural analysis

Missense variants in *ATRX* and *DAXX* were defined using MSK-IMPACT calls. Tumors were assigned ALT-positive and ALT-negative status as above, using 0.66 and 0.33 as cutoffs. To isolate the effect of missense variants, only tumors without any truncating mutation, deep deletion, or structural variant in *ATRX/DAXX* were considered when comparing ALT-positive and ALT-negative tumors. For lollipop plots, for each protein residue, we calculated the percentage of tumors with a missense variant at that position (among all tumors with a missense variant) within the ALT-positive and ALT-negative groups. Missense variants were annotated with AlphaMissense^97^ pathogenicity scores, using the published thresholds for likely benign, ambiguous, and likely pathogenic variants. For density plots, variant positions were smoothed with a Gaussian kernel (σ = 40 aa for ATRX with length 2492aa; σ = 20 aa for DAXX with length 740aa) normalized to unit area within each group (ALT +ve and ALT -ve). We then computed the log_2_ ratio of ALT-positive to ALT-negative density at every residue. Statistical significance was assessed using 2000 permutations of tumor-level ALT labels (positive or negative). For each permutation, the log_2_ density ratio was recalculated for each protein residue using these shuffled labels. Observed and permuted ratios were standardized at each residue using the mean and standard deviation of the permutation distribution. At each residue, the test statistic was the standardized log_2_ ratio. To control the family-wise error rate across residues, we applied the single-step Westfall-Young maxT procedure^98^. The maximum standardized statistic across all residues of the protein was recorded for each permutation, and its 95th percentile defined the upper bound of a simultaneous significance envelope. Residues exceeding the upper bound were considered significantly enriched in ALT-positive tumors (at a family-wise error rate of 5%), and contiguous runs of such residues were designated ALT-enriched intervals. The three ALT-enriched intervals from the positional analysis were mapped onto the cryo-EM structure of the ATRX ATPase module (residues 1474-2255) bound to an H3.3 nucleosome (PDB: 9L06). ATRX was displayed as a molecular surface, with residues within the enriched intervals colored red and the remainder grey. The structure was rendered using ChimeraX^99^. For domain level enrichment analysis, domain boundaries were taken from UniProt (ATRX: P46100, DAXX: Q9UER7), and refined to experimentally mapped boundaries where available^100-104^. Domain odds ratios for missense variants were computed to compare ALT-positive and ALT-negative tumors (conditional maximum-likelihood estimate with exact 95%CI, Fisher’s exact test, with Benjamini-Hochberg correction within each gene).

### Multivariable classifier for *ATRX*-altered tumors

2,895 *ATRX*-mutated tumors with a determinate prediction from the C-circle trained telomeric ALT classifier (731 predicted ALT-positive, and 2,164 predicted ALT-negative) were used to train a multivariable XGBoost classifier with predicted ALT labels as targets. ATRX-mutated tumors that also carried an *ATRX* structural variant, or any *DAXX* alteration (mutation, structural variant or deep deletion), were excluded from this analysis. For tumors with more than one *ATRX* mutation, the mutation with the highest VAF was used. Four feature classes were considered: (i) *ATRX* alteration type: truncating, missense and splice indicators; VAF; and relative position along the protein. (ii) tumor type (types with <20 tumors grouped as “Other”) (iii) Clinical covariates: FACETS^93^-derived purity and ploidy, fraction genome altered (FGA), TMB, MSIsensor^105^ score, age, sex, copy-number burden and breakpoint count. (iv) Co-occurring alterations: gene-level mutation, hotspot, truncating, oncogenic, promoter, focal copy-number and fusion features, arm-level gains and losses, computed from MSK-IMPACT data as described previously^106^ (*ATRX/DAXX* features, and gene alterations present in fewer than 1% of tumors were excluded). Hyperparameters were selected by randomized search over 60 configurations, maximizing 5-fold stratified cross-validated AUROC. Performance was estimated from 5-fold out-of-fold predictions of the best configuration (AUROC 0.940; AUPRC 0.839, base rate 0.253). SHAP values^64^ were computed with TreeExplainer as the average of the 10 best configurations refit to all tumors. Per-feature effects were calculated as the mean SHAP among carriers (for binary features) or among the top or bottom quartile (for continuous features). *ATRX* position effects were summarized as model-implied odds ratios, i.e. exponentiated differences in mean positional SHAP between *ATRX* missense tumors with a variant inside versus outside the domain. A 95% CI was drawn from 2,000 tumor bootstrap resamples pooled across the 10 models. SHAP values were summed among the feature classes (i.e., truncating, oncogenic, missense mutations, etc.) for gene alterations.

### Genomic instability analysis

TMB (non-synonymous mutations per Mb), fraction genome altered (FGA), MSIsensor score and MSI status were taken from MSK-IMPACT annotations, as previously described^54^. Two tools were used for MSI-High calls: MSIsensor and MiMSI^107^. TMB-high tumors were defined as those with TMB ≥ 10 mutations/Mb. Copy number segments were measured from segmentation profiles by counting the number of runs of consecutive same-state gained or lost within a chromosome, summed over all autosomes, following the previously reported CIN-score definitions^108^. Loss of heterozygosity (LOH) and whole genome doubling (WGD) were calculated from allele-specific copy number counts made with FACETS. WGD was called as previously described^109^. LOH fraction was defined as the total length of segments with a minor copy number of 0, and a total copy number of >0, divided by the total length of segments with a defined minor copy number. Mismatch-repair deficiency (MMRd) was defined as any somatic truncating mutation, homozygous deletion, oncogenic alteration (defined by OncoKB^110,111^), germline pathogenic or likely pathogenic variant in any of the following genes on the MSK-IMPACT panel: *MLH1, MSH2, MSH3, MSH6, PMS1 or PMS2*. Chromosomal-instability (CIN) signatures^67^ were quantified with CINSignatureQuantification^67,112^.

### Interpretable genomic classifier and SHAP analysis

To identify novel correlates of ALT independent of telomeric features, we trained an interpretable genomic classifier (Fig. 5A) to use clinical features and MSK-IMPACT derived genomic features in order to predict ALT-positive or ALT-negative labels of the C-circle trained telomeric classifier. 6,093 features were assembled spanning allele-specific and gene-specific hotspots, any mutation, truncating mutations, promoter mutations, focal and arm-level copy-number events, mutational signatures and burden metrics, intragenic and intergenic fusions, and clinical covariates. These features were generated from MSK-IMPACT data as described previously^106^. Samples with >= 10% tumor purity (proportion of cancer cells in tumor sample) were retained. In all, 69,190 samples were retained. The feature matrix was split into a stratified training (80%) and test (20%) set. 10% of the training data was used for a validation set. To increase the number of ALT-positive samples in the training set, we used RandomOverSampler (from imblearn) which randomly samples and repeats rows. ALT-positive samples were upsampled to get from ∼5% to ∼10% positive samples in the training set, with oversampling done using ALT-positive samples from Common-ALT histologies only. We trained an XGBoost classifier using xgboost’s XGBClassifier model and 5-fold stratified cross-validation for hyperparameter tuning. For hyperparameter tuning, we used multi-metric scoring (average precision, recall, precision and F1), refit on average precision (i.e., average precision is used to break ties). A final model was trained using the tuned hyperparameters and the validation set for early-stopping. To interpret model predictions, SHAP values were computed for each sample in training and test sets using the TreeExplainer algorithm. Because the task is binary classification, SHAP values naturally encode directionality: positive values indicate that a feature increases the predicted probability of ALT positivity, whereas negative values indicate that a feature increases the predicted probability of ALT negativity. Since most genomic variables represent the presence or absence of alterations, we focused on identifying which present mutations the model used to drive predictions toward each class (ALT-positive or ALT-negative). To identify features driving predictions toward each outcome, SHAP values were aggregated in a class-directional and presence-restricted manner. When aggregating SHAP values for correct predictions of ALT-positive samples, only positive SHAP values were retained (ALT-positive was the positive class, i.e., target = 1, in our classifier), and for ALT-negative explanations, only negative SHAP values were retained. Contributions were then restricted to where the feature was present (feature value > 0). For each feature, the mean contribution across samples in the subset was computed and normalized so that contributions summed to one across all features. These normalized values represent importance proportions corresponding to the fraction of model evidence attributable to each present feature when driving predictions toward the specified class.

### Gene-level and arm-level univariate analysis

For the genes with high SHAP values in *ATRX/DAXX/TERT* wild-type cases in Fig. S11, we calculated the percentage of ALT-positive tumors among gene-altered and gene-wild-type tumors within *ATRX/DAXX/TERT* wild-type tumors, compared with two-sided Fisher’s exact tests with BH correction. The following alterations were considered based on the SHAP analysis: *RB1* and *TP53*: OncoKB-oncogenic mutation, truncating mutation or homozygous deletion, *POT1*: any mutation; *MAP2K4* and *NCOR1*: focal amplification, *IDH1*: oncogenic mutation; NF1: oncogenic or truncating mutation. Comparisons were shown between histologies where the genes ranked highest (as determined by corrected p-values) and all remaining histologies. For the top-ranked ALT-positive arm alterations (10q, Xq, 1q, 2q; Fig. 5F), the percentage of *ATRX/DAXX/TERT* wild-type ALT-positive and ALT-negative sarcomas (soft tissue sarcoma, uterine sarcoma, and bone cancers) with a loss segment (seg mean ≤ −0.2) overlapping each 1-Mb bin was computed, counting each tumor.

### Clinical association analysis

Clinical annotation from MSK-IMPACT and MSK-CHORD^72^ was used for the following variables: vital status and follow-up, diagnosis and stage, specimen, treatment and tumor-site timelines, prior-medication status, and patient-level tumor involvement for ten organ sites (adrenal glands, bone, CNS/brain, intra-abdominal, liver, lung, lymph nodes, pleura, reproductive organs, other) derived by natural-language processing of radiology reports. Cachexia episodes for MSK-IMPACT patients were taken from the MSK-IMPACT cachexia cohort^73^. Tumors were called ALT-positive or ALT-negative at previously defined cutoffs (0.66 and 0.33 respectively). Patients were considered ALT-positive if any tumor from the patient scored as ALT-positive.

### Overall survival analysis

Kaplan–Meier curves were drawn by ALT status, and hazard ratios for ALT-positive versus ALT-negative with Wald 95% CIs and p-values were estimated by Cox proportional hazards regression (lifelines v0.30.3, CoxPHFitter). Subtype-specific HRs were computed for all histologies with ≥ 20 ALT-positive patients, ≥ 10% ALT-positive calls, and ≥ 10 patients and ≥ 5 deaths in each ALT arm. For uterine sarcoma and *IDH*-mutant glioma, additional OS comparisons were made across the four groups defined by ALT status and *ATRX/DAXX* loss (ALT-/*ATRX-DAXX* loss group was not shown due to small numbers). For osteosarcoma HRs were also computed using a single unpenalized multivariable Cox model including ALT status, age at sequencing (per 10 years), *TERT* promoter mutation, *ATRX/DAXX* loss and stage at diagnosis (IV, and unknown, versus I–III). Patients with more than one sequenced cancer type were excluded.

### Metastatic rate, burden, organotropism and cachexia

To assess tropism we restricted the cohort similar to MSK-MET^113^: adult patients (≥ 18 years) with one cancer type, one representative tumor per patient sequenced at ≥ 100× coverage, and a known primary; hematolymphoid tumors were excluded. Organ involvement came from the MSK-CHORD radiology-derived NLP tumor-site annotations. Six organs were analyzed (liver, lung, pleura, bone, CNS/brain and adrenal gland). Metastatic rate was computed as the involvement of at least one of these 6 organs, and metastatic burden was the number of organs involved. The results of these analyses are shown for uterine sarcoma, PanNET and soft tissue sarcoma, ALT-high cancer types with enough ALT-positive patients and distant metastases for testing. Association of ALT with metastasis to any of the six organs was estimated by Firth-penalized logistic regression with a penalized likelihood-ratio p value. Metastatic burden among metastatic patients was compared by Poisson regression adjusted for metastatic sample type. Involvement of each organ among metastatic patients was tested by Firth logistic regression adjusted for sample type, with BH correction across the six organs within each cancer type. Cachexia was defined as any recorded weight-loss episode of ≥ 5% in the MSK cachexia cohort^73^ and tested among patients with cachexia data by Firth logistic regression adjusted for log follow-up time. In sarcomas, all models were additionally adjusted for histologic subtype (leiomyosarcoma, liposarcoma, undifferentiated pleomorphic sarcoma/myxofibrosarcoma, other).

### Time to metastasis analysis

For time to organ metastasis, tumor site annotations were derived as previously described (MSK-CHORD^72^). For each patient, the first sequenced tumor was used to define the ALT status for that patient. Patients with the organ of interest (lung or pleura) as the primary site were excluded and tumor-site records from radiology annotations up to 30 days after sequencing were considered present at sequencing. For all metastasis-free analyses in Fig. 6F and S12I, patients with a metastatic first sample, a stage IV diagnosis on or before sequencing, or any tumor-site record outside the primary organ were excluded. For the organ-free analyses in Fig. S12F–H, only patients with a record at the organ of interest were excluded. Time ran from sequencing to the first tumor-site record at the organ, with censoring at death or last follow-up. Univariate hazard ratios from Cox regression or adjusted HRs (Fig. S12F–H: stage IV at diagnosis, prior systemic treatment, histologic subtype; Fig. S12I: histologic subtype and age at sequencing) are shown.

## Data availability

The raw sequencing data from MSK-IMPACT analysis are protected and cannot be made broadly available due to privacy laws; patient consent to deposit raw sequencing data was not obtained. De-identified data are available under restricted access to protect patient privacy in accordance with federal and state law. Raw data may be requested by contacting the corresponding authors, with appropriate institutional approvals. Data will be shared for a span of 2 years within 2 weeks of execution of a data transfer agreement. De-identified clinical and genomic data for the patients in this study will be made available on cBioPortal upon publication.

## Code availability

Custom code used in this analysis will be made available upon publication. The MSK-IMPACT data analysis pipeline, as well as additional custom programs and tools are available on the MSK GitHub repository at https://github.com/mskcc.

## Declaration of generative AI and AI-assisted technologies in the manuscript preparation process

During the preparation of this work, the authors used ChatGPT and Claude for edits and proofreading. After using these tools, the authors reviewed and edited the content as needed and they take full responsibility for the content of the published article.

## Supplementary Figures

**Figure S1.**
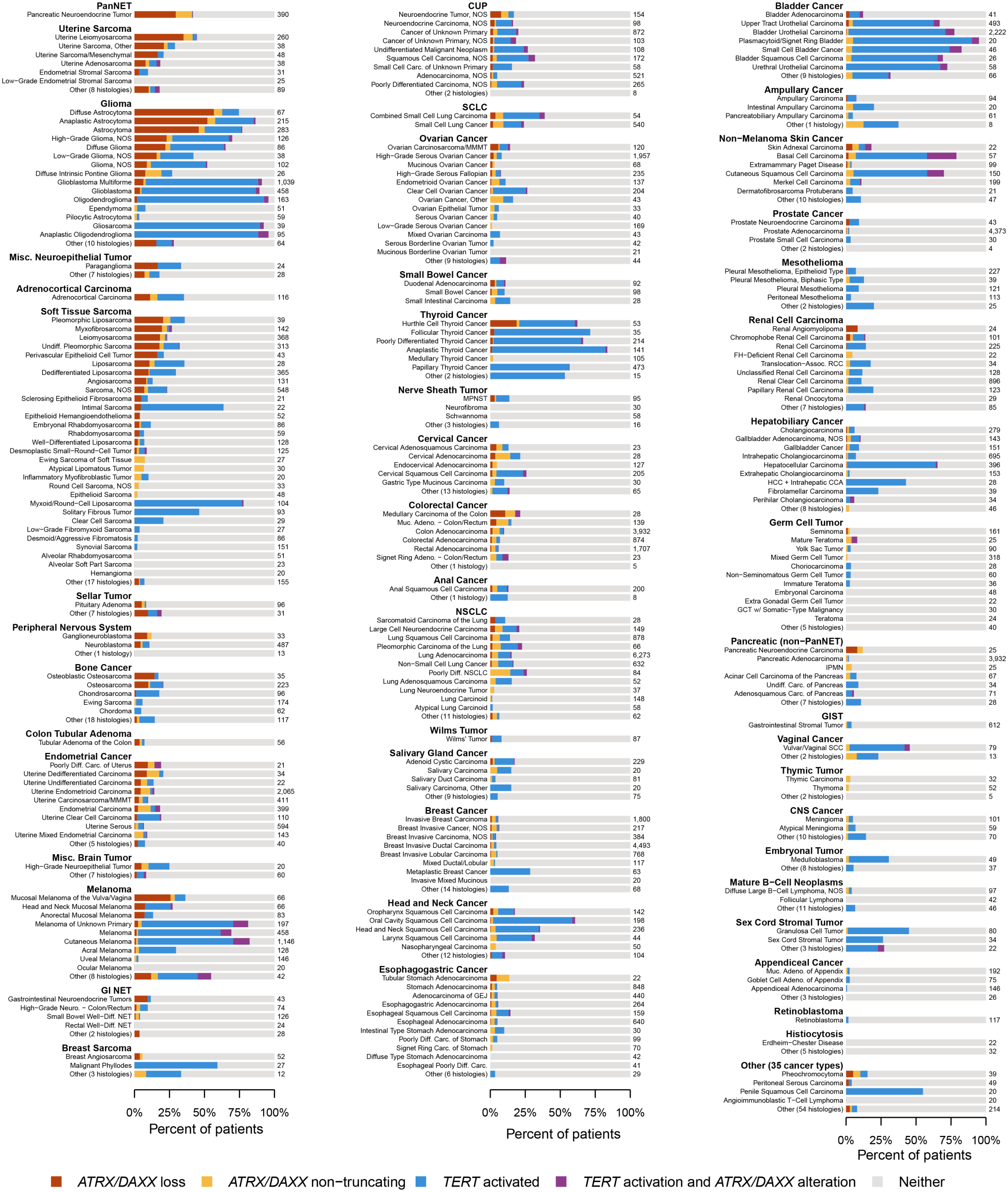
Distribution of canonical telomere maintenance mechanism genotypes across all histologies in the MSK-ALT cohort, related to Figure 1. For the cancer types in Figure 1, histology-specific counts of *ATRX/DAXX* loss, non-truncating mutations, and *TERT* activation are shown as defined in Figure 1. Tumor types with fewer than 50 patients, and histologies with fewer than 20 patients are pooled as “Other”. Tumor types are ordered as in Figure 1 (by *ATRX/DAXX* loss frequency), with histologies within each tumor type ordered the same way. NET: neuroendocrine tumor; HCC: hepatocellular carcinoma; GCT: germ cell tumor; CUP: cancer of unknown primary.

**Figure S2.**
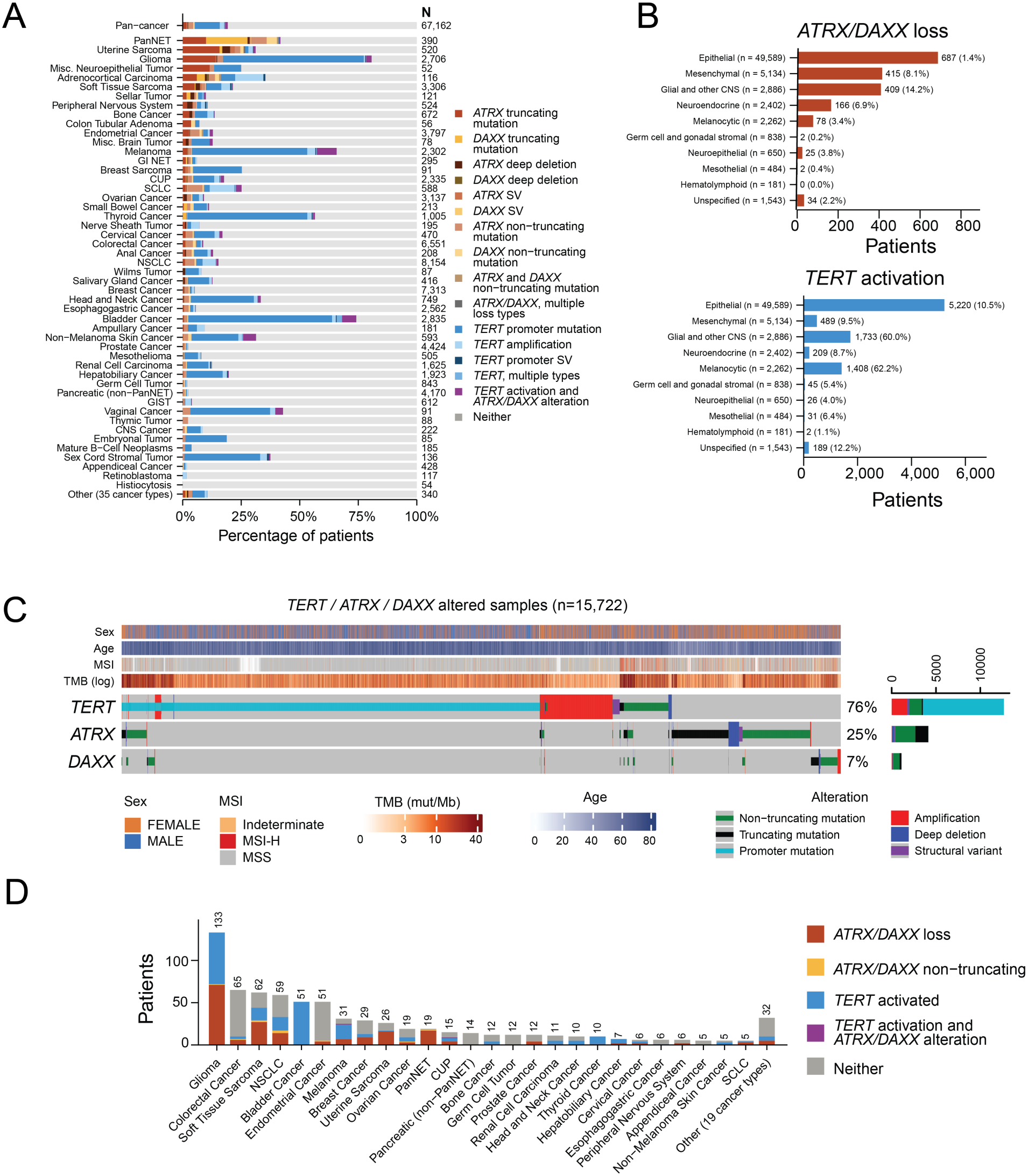
Distribution of canonical telomere maintenance mechanism genotypes across MSK-IMPACT, related to Figure 1. **(A)** Prevalence of mutations in canonical telomere maintenance mechanism-associated genes (*ATRX, DAXX, TERT*), as shown in Figure 1, here with more detailed breakdown of variant types. (**B**) Tumors were grouped by tissue type and by *ATRX/DAXX* loss (top) and *TERT* activation (bottom), showing distinct tissue distributions associated with these telomere maintenance mechanism genotypes. **(C)** Oncoprint of tumors with alterations in *TERT, ATRX* and *DAXX* in MSK-IMPACT and with levels of TMB and MSI. Tumors with co-occurring mutations in *TERT* and *ATRX/DAXX* are often TMB-high or MSI-high. **(D)** C-circle-assayed tumors per cancer type (n = 713), colored by telomere maintenance mechanism genotype class as in Figure 1D. Cancer types with fewer than five assayed tumors are pooled as “Other”. CUP: cancer of unknown primary; MSI: microsatellite instability; MSI-H: MSI-High; MSS: microsatellite stable; TMB: tumor mutational burden; GIST: gastrointestinal stromal tumor; SCLC: small cell lung cancer; NSCLC: non-small cell lung cancer; PanNET: pancreatic neuroendocrine tumor.

**Figure S3.**
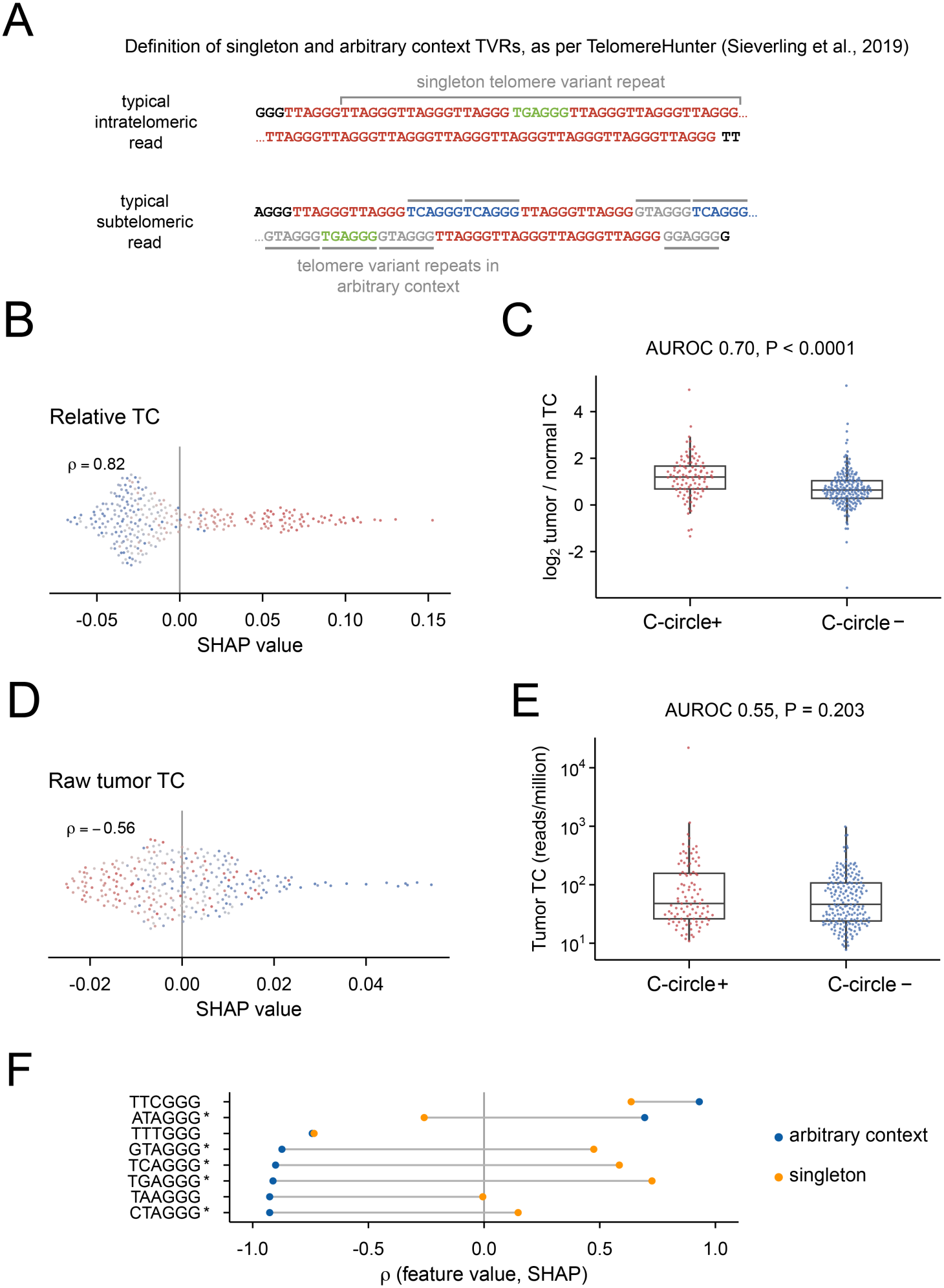
Telomere variant repeat definitions and feature attribution for telomeric content and TVRs, related to Figure 2. **(A)** Definitions of singleton and arbitrary-context telomere variant repeats (TVRs), based on TelomereHunter. A singleton is a variant hexamer flanked by three canonical TTAGGG repeats on each side, (TTAGGG)_3_-NNNGGG-(TTAGGG)_3_. Arbitrary-context TVRs are counted wherever they occur in a telomeric read, including subtelomeric-like sequence. The schematic is illustrative. **(B, D)** Out-of-fold SHAP values in the 300-tumor training set for relative telomeric content (log2 tumor/normal; B) and raw tumor telomeric content (reads per million; D), colored by feature value. Spearman correlation (ρ) was calculated between feature value and SHAP value. **(C, E)** The same features in C-circle-positive (n = 100) and C-circle-negative (n = 200) tumors. Boxes show the median and IQR, whiskers extend to 1.5× IQR and points show individual tumors. AUROC is the feature used alone as a classifier. P values are from two-sided Mann–Whitney U tests: relative telomeric content AUROC 0.70, P < 0.0001; raw tumor telomeric content AUROC 0.55, P = 0.20. **(F)** Spearman correlation (ρ) between feature value and SHAP value for the eight variant hexamers with nonzero attribution in both parameterizations, arbitrary context (per intratelomeric read) and singleton. Positive ρ means higher values push toward an ALT-positive call. Asterisks mark hexamers whose direction differs between the two parameterizations. TTGGGG and CATGGG are omitted because one of their two features received zero attribution. TVR: telomere variant repeat; TC: telomere content; AUROC: area under the receiver operating characteristic.

**Figure S4.**
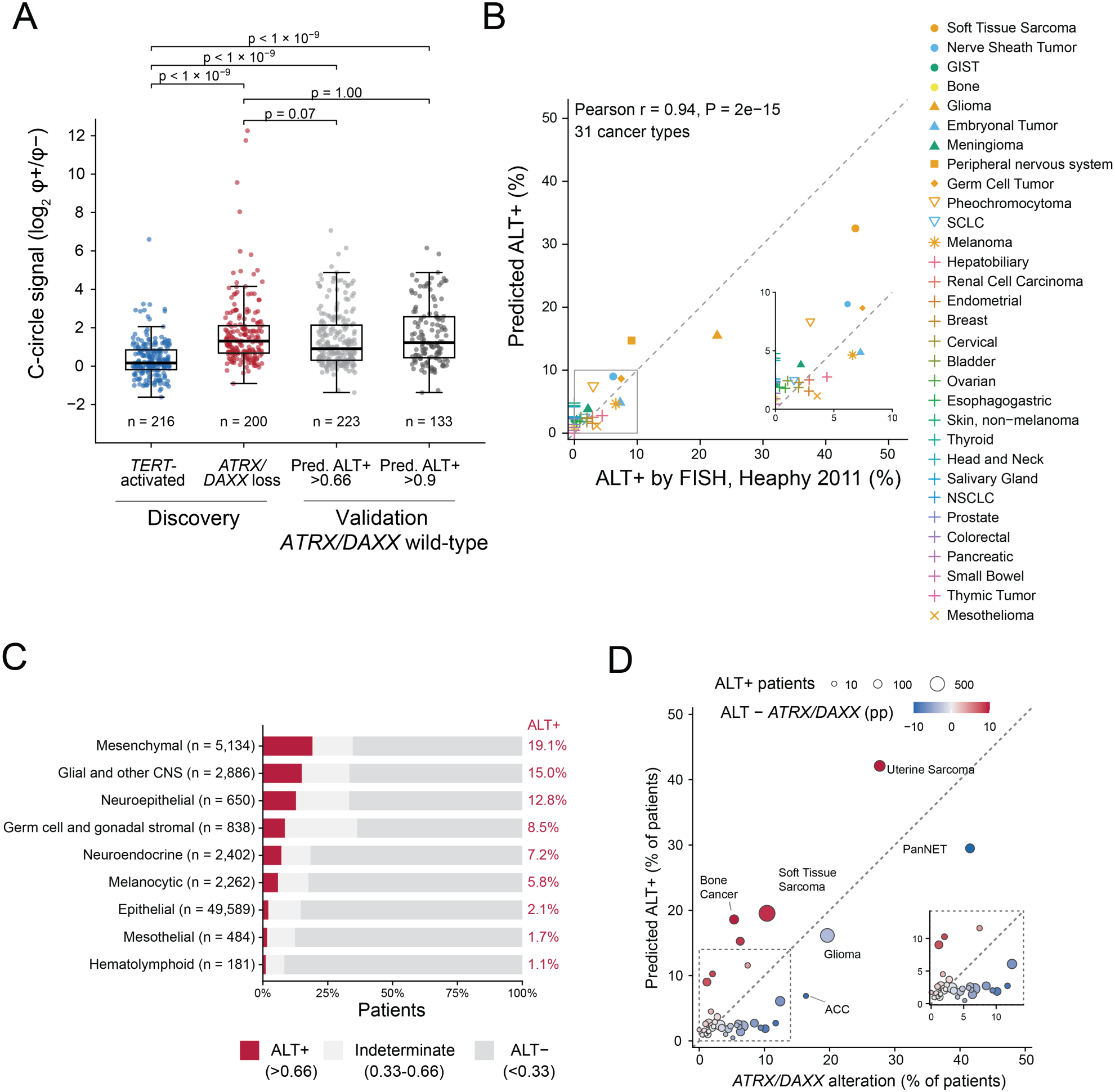
C-circle validation of ALT predictions, validation of predicted ALT prevalence against telomere FISH, and prevalence by developmental lineage, related to Figure 3. **(A)** C-circle assay validation of ALT predictions. C-circle signal (log_2_ φ+/φ-) in discovery cohort tumors (used in Fig. 1E) with *TERT*-activating alterations (n = 216) or *ATRX/DAXX* loss (n = 200), and in an independent set of tumors with residual DNA available that were predicted ALT-positive at the deployment threshold (≥ 0.66, n = 223; all *ATRX/DAXX* wild-type) or at high confidence (≥ 0.9, n = 133). Boxes show the median and interquartile range (IQR), whiskers extend to 1.5x IQR, and points show individual tumors. P values are from two-sided Mann-Whitney U tests, Bonferroni-adjusted for the five comparisons shown. **(B)** Comparison between predicted ALT prevalence in this study and ALT prevalence measured by telomere-specific FISH in Heaphy et al.^16^ 31 cancer types (57 matched subtypes with min. 20 patients in both cohorts) were compared after matching for subtype composition. Colors denote compared cancer types, and shapes denote lineage. Dashed line is shown for identity, and inset shows low (0-10%) prevalence subset. Pearson r = 0.94, P = 1.9 × 10^−15^, Spearman ρ = 0.63, P = 1.4 × 10^−4^. **(C)** Predicted ALT status by developmental lineage. Bars show the percentage of patients who are ALT-positive (≥ 0.66), indeterminate, and ALT-negative (≤ 0.33), with the percentage of ALT-positive patients shown on the right. **(D)** As in Fig. 3D, with any *ATRX/DAXX* alteration on the x axis (40 cancer types; inset, 0–14%). Predicted ALT exceeded *ATRX/DAXX* alteration prevalence in 16 and fell below it in 21 of 40 types. GIST: gastrointestinal stromal tumor; SCLC: small cell lung cancer; NSCLC: non-small cell lung cancer; PanNET: pancreatic neuroendocrine tumor; pp: percentage point.

**Figure S5.**
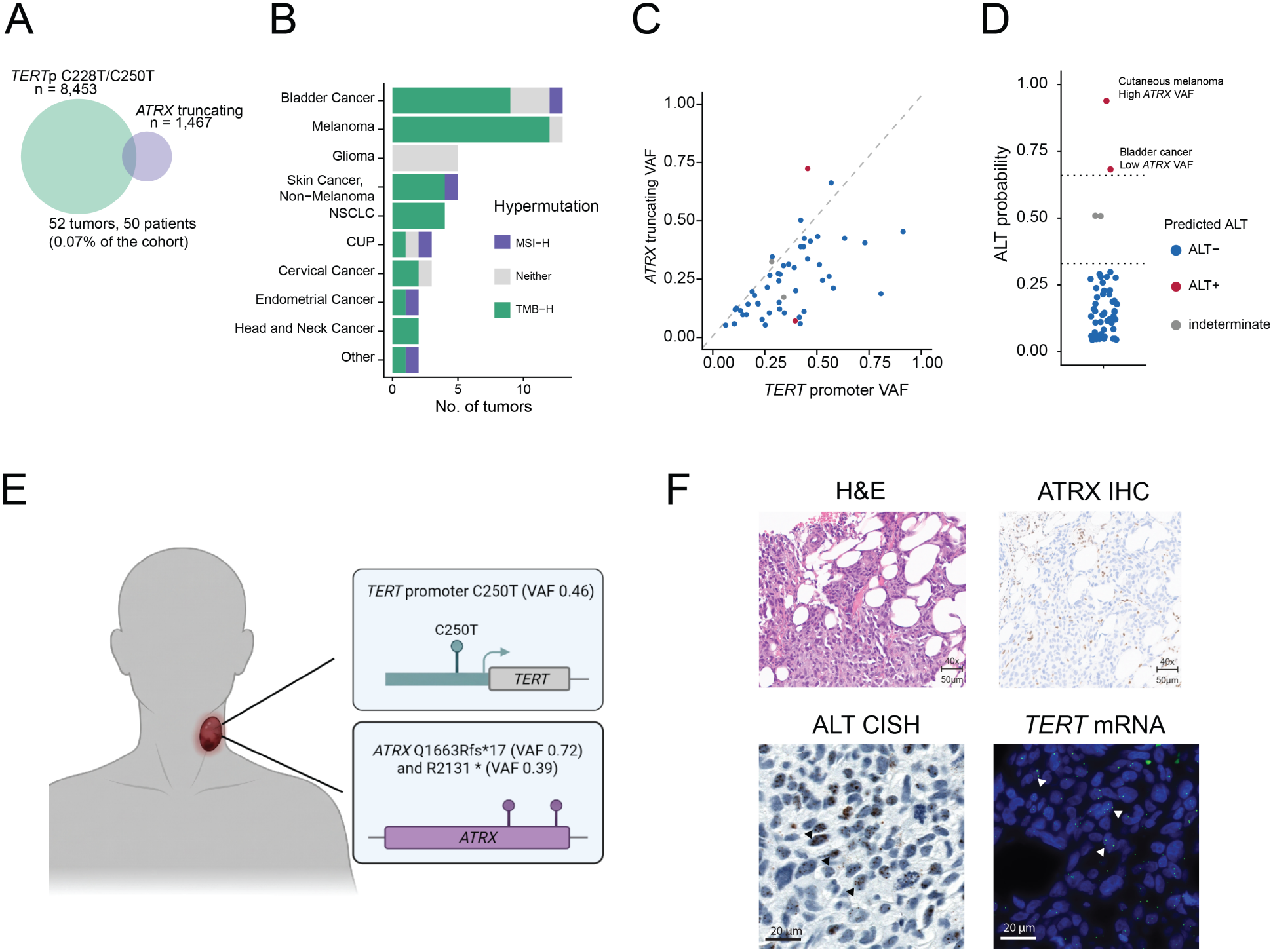
Tumors co-altered for pathogenic *TERT* promoter and truncating *ATRX* mutations are predominantly telomerase-driven, with rare ALT, related to Figure 3. **(A)** Overlap of pathogenic *TERT* and *ATRX* mutations in MSK-IMPACT cohort exists but is rare (0.07% of the cohort). **(B)** Distribution of the 52 co-altered tumors across cancer types, colored by hypermutation status: TMB-high (TMB-H), MSI-high (MSI-H), or neither. **(C)** *ATRX* truncating variant allele fraction (VAF) versus *TERT* promoter VAF for the co-altered tumors, colored by classifier-predicted ALT status (no prediction, ALT-negative, indeterminate, ALT-positive). Dashed line, equal VAF. Of the two predicted ALT-positive tumors, only a single ALT-positive tumor (nodal metastasis from a cutaneous melanoma) had both high *ATRX* and *TERT* promoter mutation VAF. **(D)** Classifier ALT probability for the co-altered tumors with predictions. Dashed lines mark the ALT-positive (≥ 0.66) and ALT-negative (≤ 0.33) thresholds. **(E)** Genetic summary of the ALT-positive cutaneous melanoma case, which was hypermutated (TMB 163 mut/Mb), microsatellite-stable, carrying a *TERT* promoter C250T mutation (VAF 0.46) and two truncating *ATRX* mutations (Q1663Rfs*17, VAF 0.72; R2131*, VAF 0.39). **(F)** Orthogonal validation of ALT-positive melanoma with *TERT* and *ATRX* alterations, including hematoxylin and eosin (H&E), ATRX immunohistochemistry showing loss of nuclear ATRX in tumor cells, ALT-CISH showing large, ultrabright intranuclear telomere foci characteristic of ALT (arrowheads), and *TERT* mRNA in situ hybridization (RNAscope) showing *TERT* expression (arrowheads, green foci). Scale bars: 50 μm (H&E and ATRX IHC, 40×) and 20 μm (ALT CISH and TERT mRNA). H&E: hematoxylin and eosin; VAF: variant allele fraction; IHC: immunohistochemistry; CISH: chromogenic in situ hybridization.

**Figure S6.**
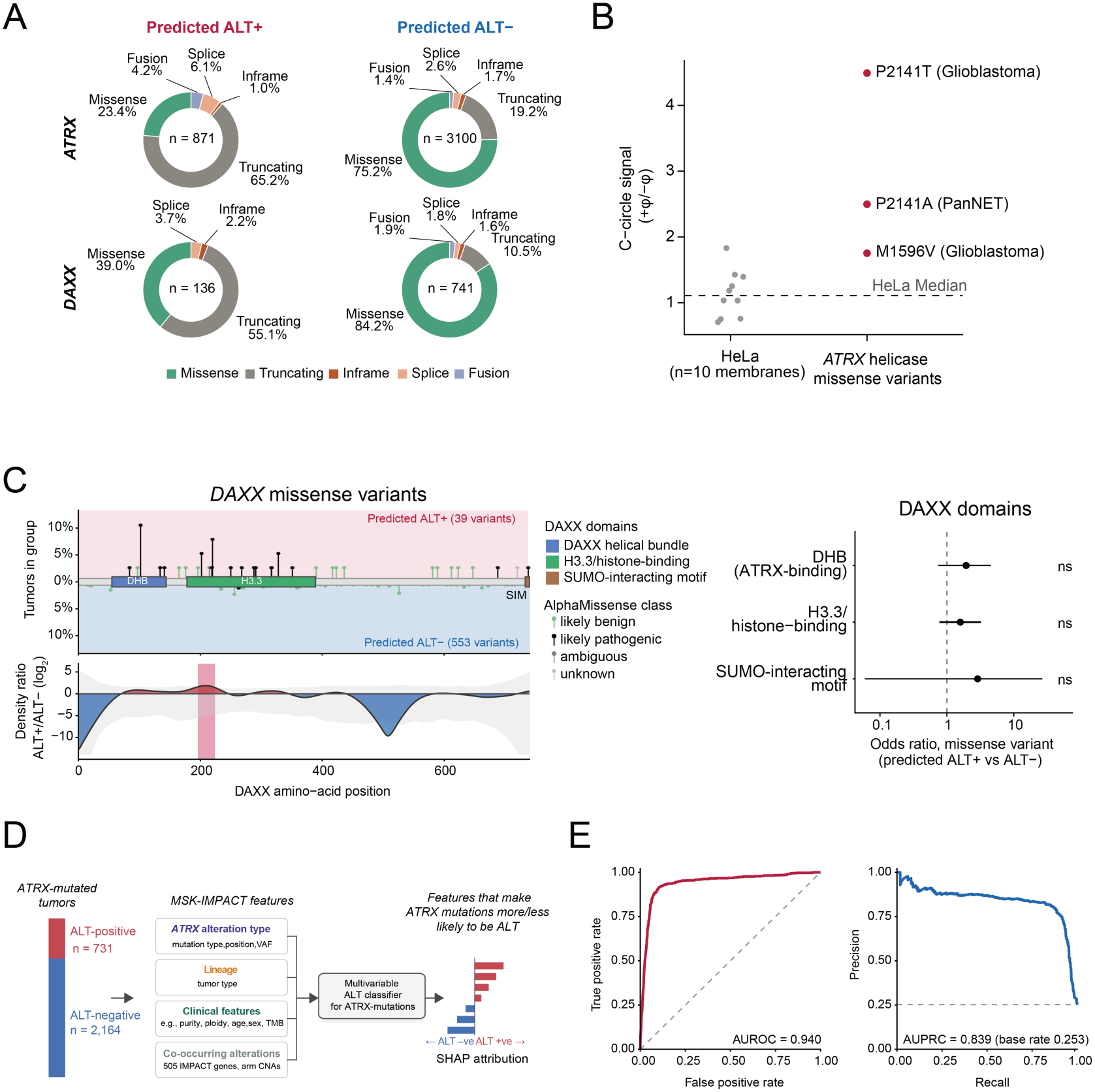
*ATRX/DAXX* alteration spectrum, C-circle validation of *ATRX* helicase variants, *DAXX* missense variants and multivariable ATRX classifier, related to Figure 4. **(A)** Composition of *ATRX* (top) and *DAXX* (bottom) alteration types (truncating, missense, splice, in-frame, fusion) in predicted ALT-positive and ALT-negative tumors (n = number of alterations). **(B)** C-circle signal (+phi/-phi) in predicted ALT-positive tumors carrying *ATRX* helicase-domain missense variants (P2141T, glioblastoma; P2141A, PanNET; M1596V, glioblastoma). HeLa controls in gray (n = 10 membranes, dashed line: HeLa median). **(C)** *DAXX* missense variants. *Left*: lollipop plot for predicted ALT-positive (39 variants) and ALT-negative (553 variants) tumors, colored by AlphaMissense class, with the log2 kernel-density ratio (σ = 20 aa) and 95% permutation envelope below. Residues highlighted in pink exceed this envelope, i.e., are enriched for ALT-positive variants. Domains: DAXX helical bundle (DHB, ATRX-binding), H3.3/histone-binding domain and SUMO-interacting motif (SIM). *Right*: domain odds ratios (variant-level Fisher’s exact test, BH-adjusted; ns, not significant). **(D)** Schematic of the multivariable ATRX classifier (see Methods). The model was trained on 2,895 *ATRX*-mutated tumors without an *ATRX* structural variant or any *DAXX* alteration (731 predicted ALT-positive, 2,164 ALT-negative), using *ATRX* alteration type, tumor type, clinical covariates and co-occurring gene- and arm-level alterations. Predictions were attributed with SHAP values, averaged over the 10 best hyperparameter settings. **(E)** Classifier performance from 5-fold out-of-fold predictions. *Left*: ROC curve (AUROC = 0.940). *Right*: precision–recall curve (AUPRC = 0.839; dashed line, base rate 0.253).

**Figure S7.**
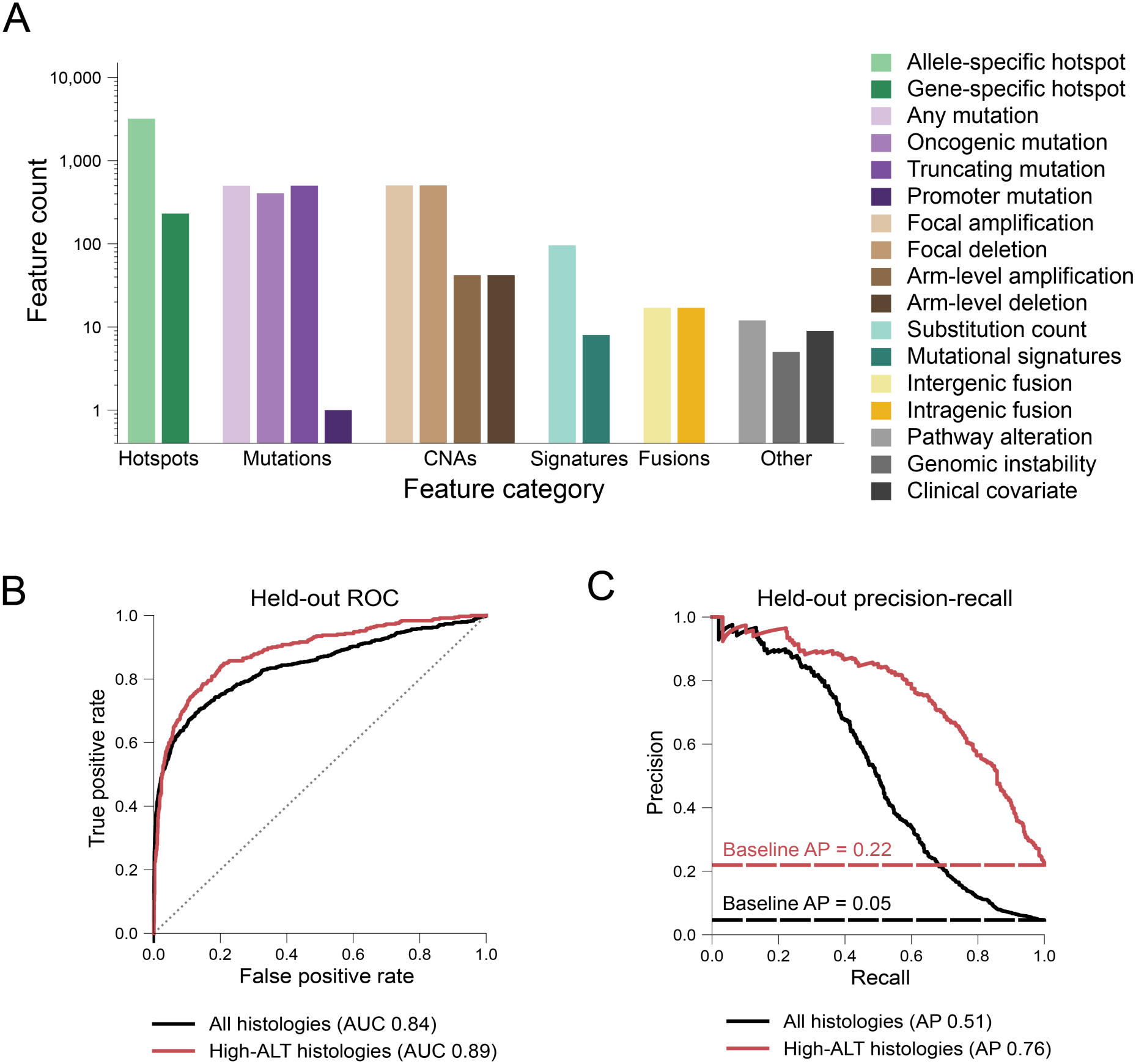
Composition and performance of the interpretable genomic classifier, related to Figure 5. **(A)** Number of model features in each category and subcategory (log scale). **(B)** ROC curves and **(C)** precision–recall curves on the held-out test set (n = 13,826; 647 ALT-positive) for all histologies (AUROC 0.84, AP 0.51) and for pooled high-ALT histologies (n = 1,693; 372 ALT-positive; AUROC 0.89, AP 0.76). High-ALT histologies were those with ALT prevalence ≥ 10% and at least 10 ALT-positive tumors in the test split: uterine sarcoma, PanNET, peripheral nervous system, soft tissue sarcoma, bone cancer, glioma and germ cell tumor. Dashed lines in **(C)** mark the baseline average precision (AP), i.e. the ALT prevalence (0.05 for all histologies, 0.22 for high-ALT histologies). CNA: copy number alteration; AP: average precision; ROC: Receiver operating characteristic.

**Figure S8.**
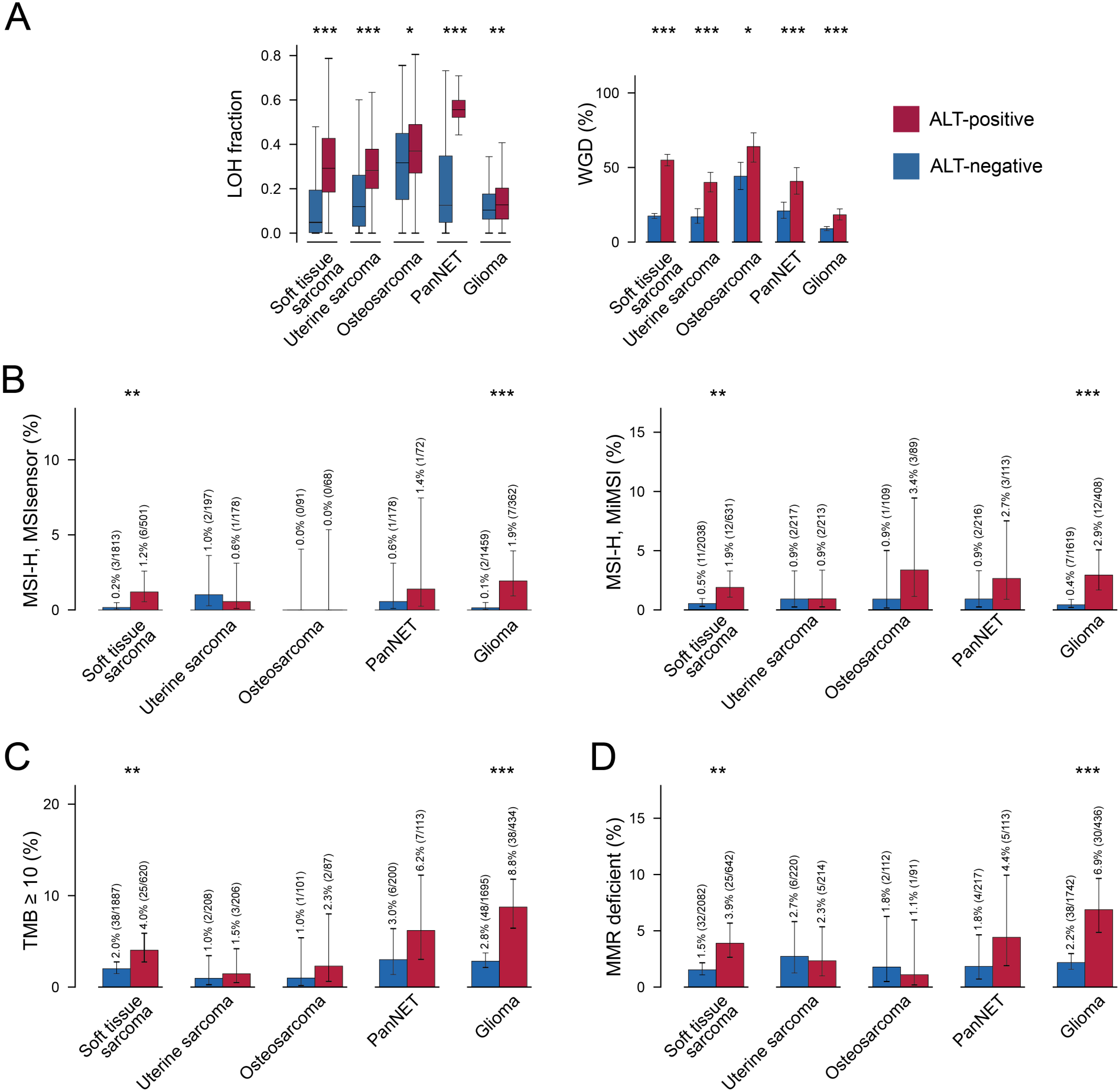
Additional genomic-instability measures by ALT status in ALT-common cancer types, related to Figure 5. **(A)** Fraction of the autosomal genome with loss of heterozygosity (LOH; left) and the percentage of tumors with whole-genome doubling (WGD; right), both derived from FACETS. **(B)** Percentage of tumors that are MSI-high by MSIsensor (score ≥ 10; left) and by MiMSI (right). **(C)** Percentage of tumors with TMB ≥ 10 mutations/Mb. **(D)** Percentage of tumors with mismatch-repair deficiency, defined as a somatic oncogenic, truncating or homozygously deleted alteration, or a germline pathogenic or likely pathogenic variant, in *MLH1, MSH2, MSH6, PMS2, MSH3* or *PMS1*. Bars show percentages with Wilson 95% confidence intervals, labeled as % (k/n). Each patient contributes one tumor. LOH was compared by Mann–Whitney U test and the binary measures by Fisher’s exact test, with BH correction within each cancer type. Stars and abbreviations as in Fig. 5C. LOH: Loss of heterozygosity; WGD: whole genome doubling; PanNET: pancreatic neuroendocrine tumor; TMB: tumor mutational burden; MMR: mismatch repair; MSI-H: microsatellite instability-high.

**Figure S9.**
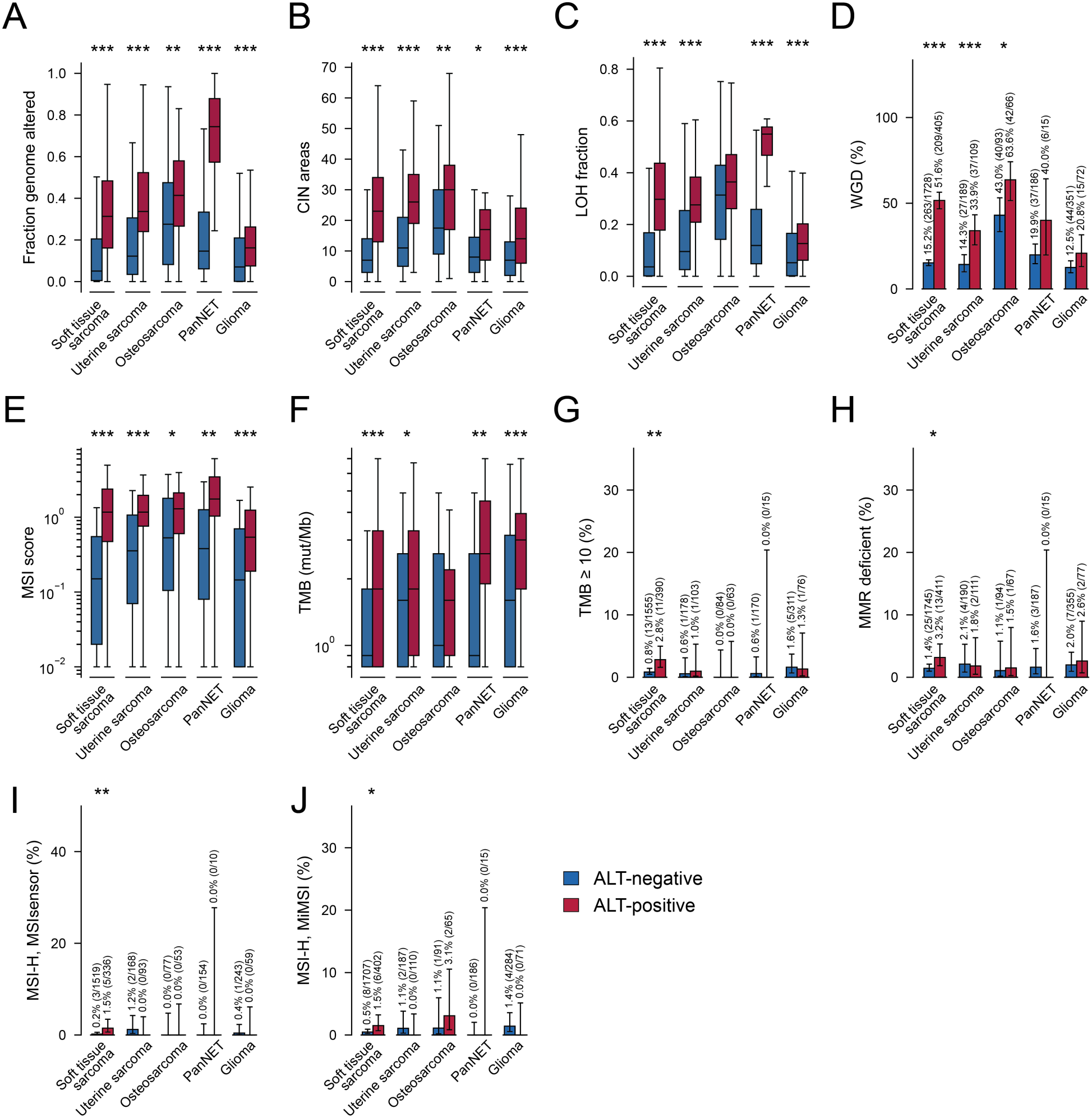
Genomic instability by ALT status in *ATRX/DAXX/TERT* wild-type tumors, related to Figure 5. **(A)**-**(J)** The measures from Fig. 5C and Fig. S8 (FGA, CIN areas, LOH fraction, WGD, MSI score, TMB, TMB ≥ 10, mismatch-repair deficiency, and MSI-high by MSIsensor and by MiMSI) after restricting to tumors with no *ATRX, DAXX* or *TERT* alteration among the model features. The wild-type cohort comprised 410/1,728 (soft tissue sarcoma), 111/185 (uterine sarcoma), 67/94 (osteosarcoma), 15/187 (PanNET) and 76/354 (glioma) ALT-positive/ALT-negative patients for FGA. Statistics as in Fig. 5C and Fig. S8. CIN: chromosomal instability; LOH: loss of heterozygosity; WGD: whole genome doubling; TMB: tumor mutational burden; PanNET: pancreatic neuroendocrine tumor; MMR: mismatch repair; MSI-H: microsatellite instability-high.

**Figure S10.**
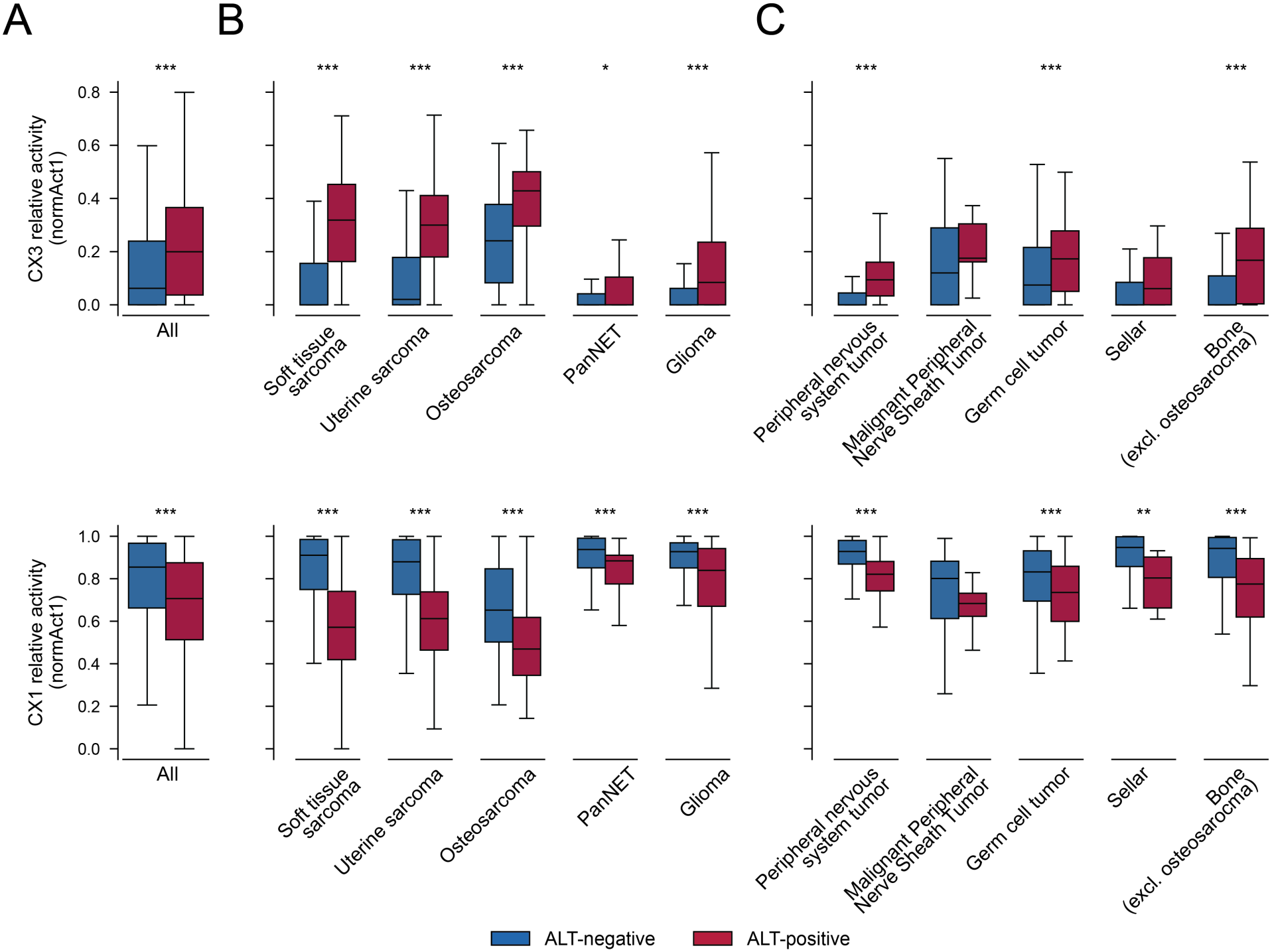
Copy-number signatures CX1 and CX3 by ALT status, related to Figure 5. Relative activities of the chromosomal-instability signatures CX3 (top) and CX1 (bottom) in ALT-positive and ALT-negative tumors across (**A**) all tumors, **(B)** in the five ALT-common cancer types depicted in Fig. 5C (soft tissue sarcoma, uterine sarcoma, osteosarcoma, PanNET, and glioma), and **(C)** in additional cancer types with ≥10% predicted ALT-positive tumors (min. 10 ALT-positive and 10 ALT-negative patients). The last group included peripheral nervous system tumors, malignant peripheral nerve sheath tumor, germ cell tumors, sellar tumors, and bone cancers, excluding osteosarcoma. ALT-positive and ALT-negative tumors compared with Mann–Whitney U test, with BH correction; *, q < 0.05; **, q < 0.01; ***, q < 0.001.

**Figure S11.**
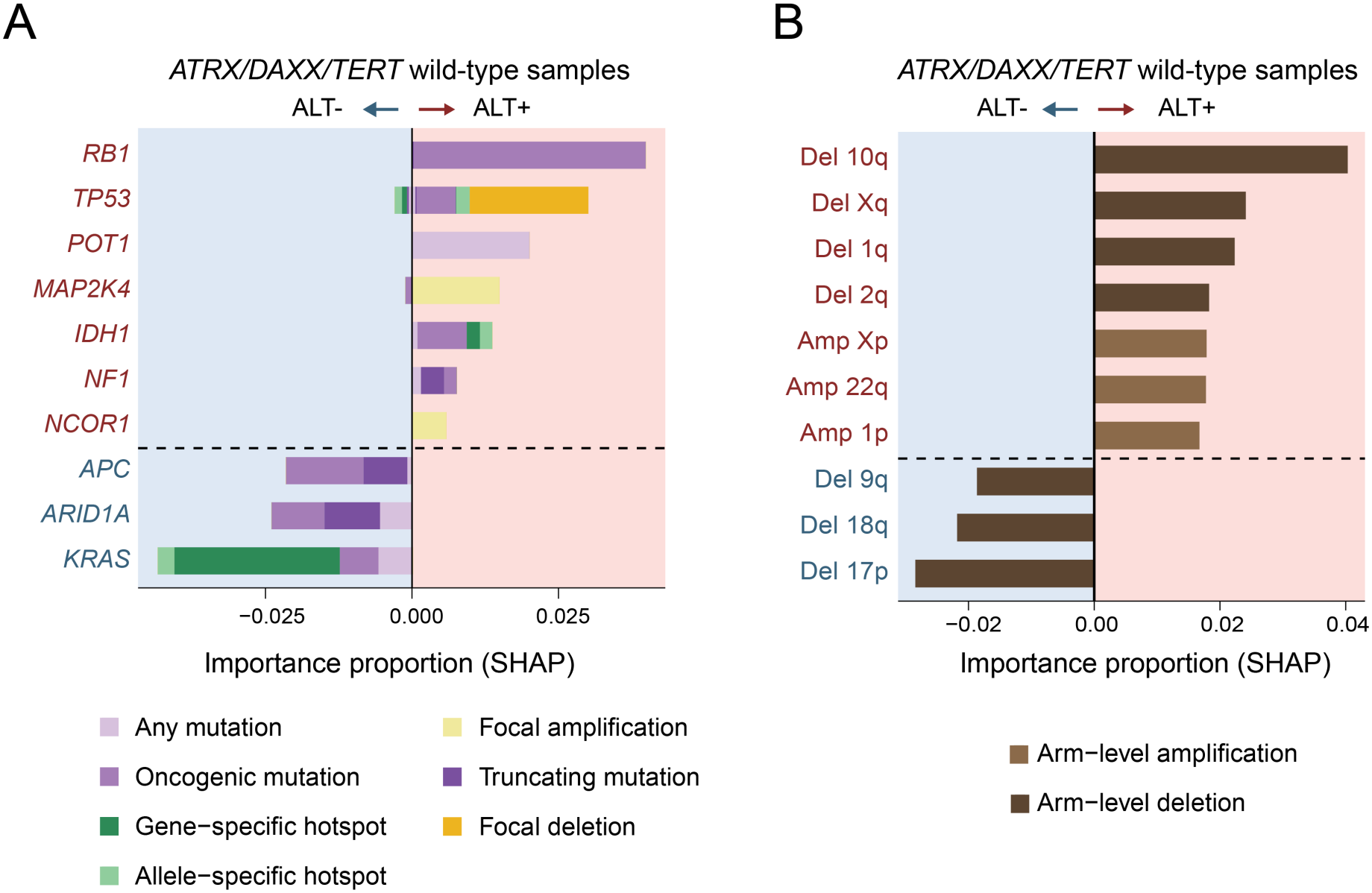
Gene- and arm-level feature importance in the genomic ALT classifier for *ATRX/DAXX/TERT* wild-type tumors, related to Figure 5. Normalized present-feature SHAP importance toward ALT-positive (right) and ALT-negative (left) calls for **(A)** gene-level features (mutations, hotspots, focal copy-number alterations and promoter mutations) and **(B)** arm-level copy-number alterations contributing most to each call, in *ATRX/DAXX/TERT* wild-type tumors (within correct classifications for the clinicogenomic model, n = 1,106 ALT-positive, n = 45,144 ALT-negative). Gene-level bars are stacked by alteration type. The dashed line separates the seven features contributing most toward ALT-positive calls from the three contributing most toward ALT-negative calls.

**Figure S12.**
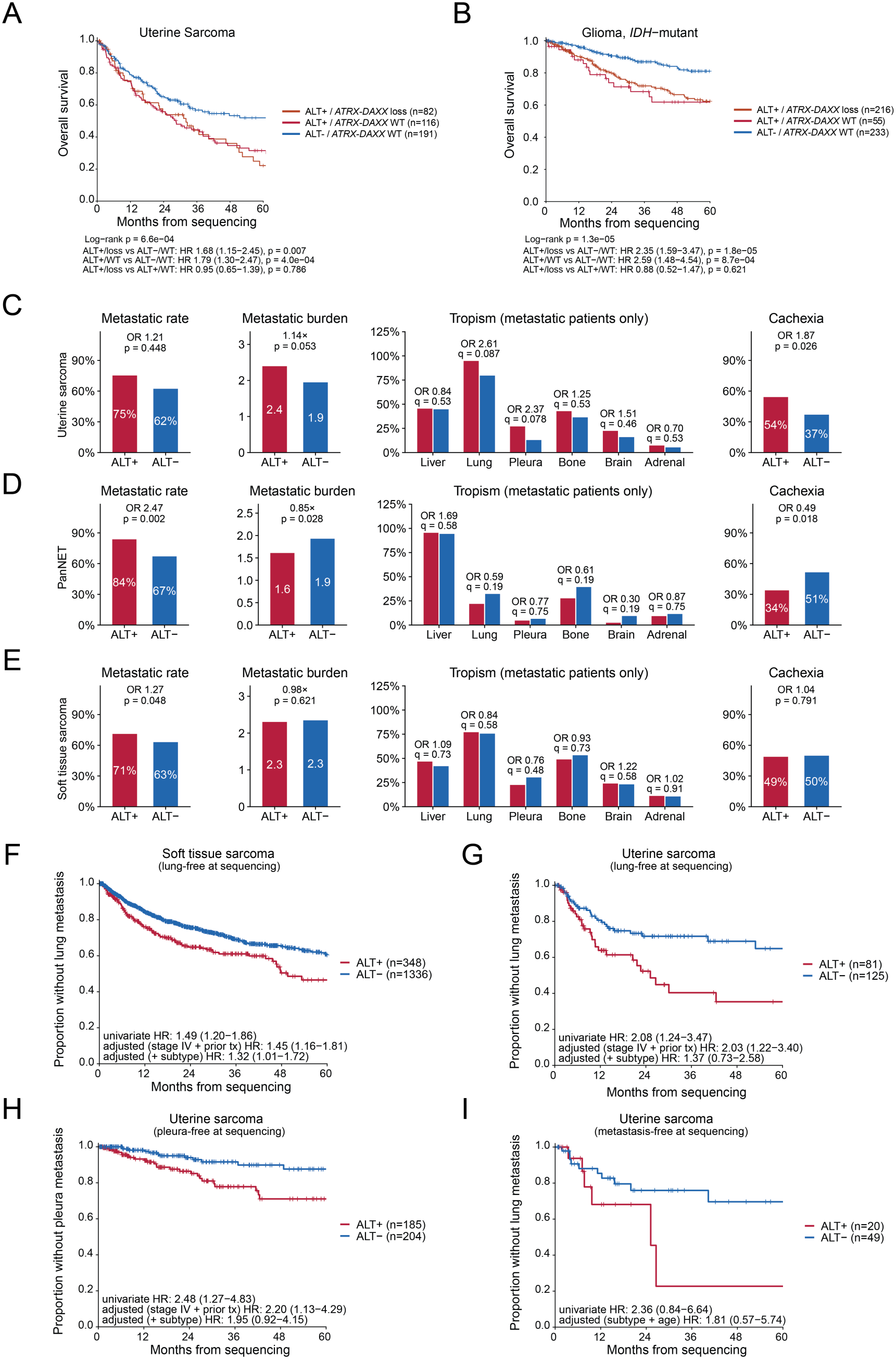
Overall survival by ALT and *ATRX/DAXX* status, and metastatic rate, burden, organ tropism, cachexia, and time to metastasis by predicted ALT status, related to Figure 6. **(A and B)** Kaplan-Meier estimates of overall survival (from time of sequencing) in **(A)** uterine sarcoma and **(B)** *IDH*-mutant glioma, stratified by predicted ALT status and *ATRX/DAXX* loss. The log-rank p value is for three-group comparison, with pairwise hazard ratios (HRs) with 95% CIs and p values from univariable Cox regression. Ticks mark censored patients. **(C-E)** Metastatic phenotypes in **(C)** uterine sarcoma, **(D)** PanNET, and **(E)** soft tissue sarcoma. From left: metastatic rate (for 6 organ sites, liver, lung, pleura, bone, brain and adrenal gland); metastatic burden (the mean number of organs involved in metastatic patients); per site involvement (the percentage of metastatic patients for each organ involved); and cancer cachexia (the percentage of patients with a recorded weight-loss episode of at least 5%). Predicted ALT status was used as described (ALT-positive ≥ 0.66, ALT-negative ≤ 0.33). Odds ratios (OR, ALT-positive versus ALT-negative) from Firth logistic regression for metastatic rate and site involvement, and rate ratios from Poisson regression for burden. The burden and site models, fit among metastatic patients, additionally adjust for sample type (primary or metastatic), and q values are BH-corrected within each cancer type. Cachexia ORs are from Firth logistic regression adjusted for log follow-up time. Bold marks p < 0.05, or q < 0.1 for site involvement. **(F to I)** Kaplan–Meier estimates of time to organ metastasis by ALT status for **(F)** lung metastasis in soft tissue sarcoma and **(G)** in uterine sarcoma, among patients without lung involvement at sequencing; **(H)** pleural metastasis in uterine sarcoma among patients without pleural involvement at sequencing; and **(I)** lung metastasis in uterine sarcoma among patients with no metastatic disease at sequencing (as in Fig. 6F). Involvement recorded within 30 days of sequencing was considered present at sequencing. Events are the first subsequent tumor-site record at that organ, with patients censored at last follow-up or death. Panels F to H show the univariate Cox HR (95% CI), the HR adjusted for stage IV at diagnosis and prior treatment, and the HR additionally adjusted for histologic subtype. Panel I shows the univariate HR and the HR adjusted for histologic subtype and age at sequencing.

## Supplementary Tables

**Table S1:** List of genes included in MSK-IMPACT sequencing panels (341-505 genes)

**Table S2:** Prevalence of alterations in canonical genes involved in telomere maintenance mechanisms (*ATRX, DAXX*, and *TERT*) across the cohort in this study, for each cancer type.

**Table S3:** Prevalence of alterations in canonical genes involved in telomere maintenance mechanisms (*ATRX, DAXX*, and *TERT*) across all 78,709 tumors in the cohort, for each cancer histology.

**Table S4:** Predicted prevalence of ALT for each cancer type in the cohort, using predictions of the ALT classifier for 78,709 tumors.

**Table S5:** Predicted prevalence of ALT for each cancer histology in the cohort, using predictions of the ALT classifier for 78,709 tumors.

**Table S6:** Literature-based ALT tiers for 128 histologies, assigned based on summarized evidence across 110 studies with functional measurements of ALT, used for Fig. 3.

## Notes

### Author Declarations

Ethics committee/IRB of Memorial Sloan Kettering Cancer Center gave ethical approval for this work (protocol #12-245; NCT01775072).

## References

1. Hanahan, D. (2026). Hallmarks of cancer-Then and now, and beyond. Cell 189, 2254–2277. 10.1016/j.cell.2025.12.049.

2. Kim, N.W., Piatyszek, M.A., Prowse, K.R., Harley, C.B., West, M.D., Ho, P.L., Coviello, G.M., Wright, W.E., Weinrich, S.L., and Shay, J.W. (1994). Specific association of human telomerase activity with immortal cells and cancer. Science 266, 2011–2015. 10.1126/science.7605428.

3. Zhang, A., Zheng, C., Lindvall, C., Hou, M., Ekedahl, J., Lewensohn, R., Yan, Z., Yang, X., Henriksson, M., Blennow, E., et al. (2000). Frequent amplification of the telomerase reverse transcriptase gene in human tumors. Cancer Res 60, 6230–6235.

4. Horn, S., Figl, A., Rachakonda, P.S., Fischer, C., Sucker, A., Gast, A., Kadel, S., Moll, I., Nagore, E., Hemminki, K., et al. (2013). TERT promoter mutations in familial and sporadic melanoma. Science 339, 959–961. 10.1126/science.1230062.

5. Huang, F.W., Hodis, E., Xu, M.J., Kryukov, G.V., Chin, L., and Garraway, L.A. (2013). Highly recurrent TERT promoter mutations in human melanoma. Science 339, 957–959. 10.1126/science.1229259.

6. Killela, P.J., Reitman, Z.J., Jiao, Y., Bettegowda, C., Agrawal, N., Diaz, L.A., Jr., Friedman, A.H., Friedman, H., Gallia, G.L., Giovanella, B.C., et al. (2013). TERT promoter mutations occur frequently in gliomas and a subset of tumors derived from cells with low rates of self-renewal. Proc Natl Acad Sci U S A 110, 6021–6026. 10.1073/pnas.1303607110.

7. Peifer, M., Hertwig, F., Roels, F., Dreidax, D., Gartlgruber, M., Menon, R., Kramer, A., Roncaioli, J.L., Sand, F., Heuckmann, J.M., et al. (2015). Telomerase activation by genomic rearrangements in highrisk neuroblastoma. Nature 526, 700–704. 10.1038/nature14980.

8. Bryan, T.M., Englezou, A., Dalla-Pozza, L., Dunham, M.A., and Reddel, R.R. (1997). Evidence for an alternative mechanism for maintaining telomere length in human tumors and tumor-derived cell lines. Nat Med 3, 1271–1274. 10.1038/nm1197-1271.

9. Cho, N.W., Dilley, R.L., Lampson, M.A., and Greenberg, R.A. (2014). Interchromosomal homology searches drive directional ALT telomere movement and synapsis. Cell 159, 108–121. 10.1016/j.cell.2014.08.030.

10. Dilley, R.L., Verma, P., Cho, N.W., Winters, H.D., Wondisford, A.R., and Greenberg, R.A. (2016). Break-induced telomere synthesis underlies alternative telomere maintenance. Nature 539, 54–58. 10.1038/nature20099.

11. Min, J., Wright, W.E., and Shay, J.W. (2017). Alternative Lengthening of Telomeres Mediated by Mitotic DNA Synthesis Engages Break-Induced Replication Processes. Mol Cell Biol 37. 10.1128/MCB.00226-17.

12. Zhang, J.M., Yadav, T., Ouyang, J., Lan, L., and Zou, L. (2019). Alternative Lengthening of Telomeres through Two Distinct Break-Induced Replication Pathways. Cell Rep 26, 955–968 e953. 10.1016/j.celrep.2018.12.102.

13. Hakin-Smith, V., Jellinek, D.A., Levy, D., Carroll, T., Teo, M., Timperley, W.R., McKay, M.J., Reddel, R.R., and Royds, J.A. (2003). Alternative lengthening of telomeres and survival in patients with glioblastoma multiforme. Lancet 361, 836–838. 10.1016/s0140-6736(03)12681-5.

14. Ulaner, G.A., Huang, H.Y., Otero, J., Zhao, Z., Ben-Porat, L., Satagopan, J.M., Gorlick, R., Meyers, P., Healey, J.H., Huvos, A.G., et al. (2003). Absence of a telomere maintenance mechanism as a favorable prognostic factor in patients with osteosarcoma. Cancer Res 63, 1759–1763.

15. Henson, J.D., Hannay, J.A., McCarthy, S.W., Royds, J.A., Yeager, T.R., Robinson, R.A., Wharton, S.B., Jellinek, D.A., Arbuckle, S.M., Yoo, J., et al. (2005). A robust assay for alternative lengthening of telomeres in tumors shows the significance of alternative lengthening of telomeres in sarcomas and astrocytomas. Clin Cancer Res 11, 217–225.

16. Heaphy, C.M., Subhawong, A.P., Hong, S.M., Goggins, M.G., Montgomery, E.A., Gabrielson, E., Netto, G.J., Epstein, J.I., Lotan, T.L., Westra, W.H., et al. (2011). Prevalence of the alternative lengthening of telomeres telomere maintenance mechanism in human cancer subtypes. Am J Pathol 179, 1608–1615. 10.1016/j.ajpath.2011.06.018.

17. Heaphy, C.M., de Wilde, R.F., Jiao, Y., Klein, A.P., Edil, B.H., Shi, C., Bettegowda, C., Rodriguez, F.J., Eberhart, C.G., Hebbar, S., et al. (2011). Altered telomeres in tumors with ATRX and DAXX mutations. Science 333, 425. 10.1126/science.1207313.

18. Jiao, Y., Shi, C., Edil, B.H., de Wilde, R.F., Klimstra, D.S., Maitra, A., Schulick, R.D., Tang, L.H., Wolfgang, C.L., Choti, M.A., et al. (2011). DAXX/ATRX, MEN1, and mTOR pathway genes are frequently altered in pancreatic neuroendocrine tumors. Science 331, 1199–1203. 10.1126/science.1200609.

19. Cheung, N.K., Zhang, J., Lu, C., Parker, M., Bahrami, A., Tickoo, S.K., Heguy, A., Pappo, A.S., Federico, S., Dalton, J., et al. (2012). Association of age at diagnosis and genetic mutations in patients with neuroblastoma. Jama 307, 1062–1071. 10.1001/jama.2012.228.

20. Schwartzentruber, J., Korshunov, A., Liu, X.Y., Jones, D.T., Pfaff, E., Jacob, K., Sturm, D., Fontebasso, A.M., Quang, D.A., Tonjes, M., et al. (2012). Driver mutations in histone H3.3 and chromatin remodelling genes in paediatric glioblastoma. Nature 482, 226–231. 10.1038/nature10833.

21. Mangerel, J., Price, A., Castelo-Branco, P., Brzezinski, J., Buczkowicz, P., Rakopoulos, P., Merino, D., Baskin, B., Wasserman, J., Mistry, M., et al. (2014). Alternative lengthening of telomeres is enriched in, and impacts survival of TP53 mutant pediatric malignant brain tumors. Acta Neuropathol 128, 853–862. 10.1007/s00401-014-1348-1.

22. Lee, J.C., Jeng, Y.M., Liau, J.Y., Tsai, J.H., Hsu, H.H., and Yang, C.Y. (2015). Alternative lengthening of telomeres and loss of ATRX are frequent events in pleomorphic and dedifferentiated liposarcomas. Mod Pathol 28, 1064–1073. 10.1038/modpathol.2015.67.

23. Liau, J.Y., Lee, J.C., Tsai, J.H., Yang, C.Y., Liu, T.L., Ke, Z.L., Hsu, H.H., and Jeng, Y.M. (2015). Comprehensive screening of alternative lengthening of telomeres phenotype and loss of ATRX expression in sarcomas. Mod Pathol 28, 1545–1554. 10.1038/modpathol.2015.114.

24. Hartlieb, S.A., Sieverling, L., Nadler-Holly, M., Ziehm, M., Toprak, U.H., Herrmann, C., Ishaque, N., Okonechnikov, K., Gartlgruber, M., Park, Y.G., et al. (2021). Alternative lengthening of telomeres in childhood neuroblastoma from genome to proteome. Nat Commun 12, 1269. 10.1038/s41467-021-21247-8.

25. MacKenzie, D., Jr., Watters, A.K., To, J.T., Young, M.W., Muratori, J., Wilkoff, M.H., Abraham, R.G., Plummer, M.M., and Zhang, D. (2021). ALT Positivity in Human Cancers: Prevalence and Clinical Insights. Cancers (Basel) 13. 10.3390/cancers13102384.

26. Stundon, J.L., Ijaz, H., Gaonkar, K.S., Kaufman, R.S., Jin, R., Karras, A., Vaksman, Z., Kim, J., Corbett, R.J., Lueder, M.R., et al. (2023). Alternative lengthening of telomeres (ALT) in pediatric high-grade gliomas can occur without ATRX mutation and is enriched in patients with pathogenic germline mismatch repair (MMR) variants. Neuro Oncol 25, 1331–1342. 10.1093/neuonc/noac278.

27. Henson, J.D., Cao, Y., Huschtscha, L.I., Chang, A.C., Au, A.Y., Pickett, H.A., and Reddel, R.R. (2009). DNA C-circles are specific and quantifiable markers of alternative-lengthening-of-telomeres activity. Nat Biotechnol 27, 1181–1185. 10.1038/nbt.1587.

28. Yeager, T.R., Neumann, A.A., Englezou, A., Huschtscha, L.I., Noble, J.R., and Reddel, R.R. (1999). Telomerase-negative immortalized human cells contain a novel type of promyelocytic leukemia (PML) body. Cancer Res 59, 4175–4179.

29. Arora, R., Lee, Y., Wischnewski, H., Brun, C.M., Schwarz, T., and Azzalin, C.M. (2014). RNaseH1 regulates TERRA-telomeric DNA hybrids and telomere maintenance in ALT tumour cells. Nat Commun 5, 5220. 10.1038/ncomms6220.

30. Conomos, D., Stutz, M.D., Hills, M., Neumann, A.A., Bryan, T.M., Reddel, R.R., and Pickett, H.A. (2012). Variant repeats are interspersed throughout the telomeres and recruit nuclear receptors in ALT cells. J Cell Biol 199, 893–906. 10.1083/jcb.201207189.

31. Marzec, P., Armenise, C., Perot, G., Roumelioti, F.M., Basyuk, E., Gagos, S., Chibon, F., and Dejardin, J. (2015). Nuclear-receptor-mediated telomere insertion leads to genome instability in ALT cancers. Cell 160, 913–927. 10.1016/j.cell.2015.01.044.

32. Flynn, R.L., Cox, K.E., Jeitany, M., Wakimoto, H., Bryll, A.R., Ganem, N.J., Bersani, F., Pineda, J.R., Suva, M.L., Benes, C.H., et al. (2015). Alternative lengthening of telomeres renders cancer cells hypersensitive to ATR inhibitors. Science 347, 273–277. 10.1126/science.1257216.

33. Goncalves, T., Zoumpoulidou, G., Alvarez-Mendoza, C., Mancusi, C., Collopy, L.C., Strauss, S.J., Mittnacht, S., and Tomita, K. (2020). Selective Elimination of Osteosarcoma Cell Lines with Short Telomeres by Ataxia Telangiectasia and Rad3-Related Inhibitors. ACS Pharmacol Transl Sci 3, 1253–1264. 10.1021/acsptsci.0c00125.

34. Silva, B., Pentz, R., Figueira, A.M., Arora, R., Lee, Y.W., Hodson, C., Wischnewski, H., Deans, A.J., and Azzalin, C.M. (2019). FANCM limits ALT activity by restricting telomeric replication stress induced by deregulated BLM and R-loops. Nat Commun 10, 2253. 10.1038/s41467-019-10179-z.

35. Pan, X., Chen, Y., Biju, B., Ahmed, N., Kong, J., Goldenberg, M., Huang, J., Mohan, N., Klosek, S., Parsa, K., et al. (2019). FANCM suppresses DNA replication stress at ALT telomeres by disrupting TERRA R-loops. Sci Rep 9, 19110. 10.1038/s41598-019-55537-5.

36. Lu, R., O’Rourke, J.J., Sobinoff, A.P., Allen, J.A.M., Nelson, C.B., Tomlinson, C.G., Lee, M., Reddel, R.R., Deans, A.J., and Pickett, H.A. (2019). The FANCM-BLM-TOP3A-RMI complex suppresses alternative lengthening of telomeres (ALT). Nat Commun 10, 2252. 10.1038/s41467-019-10180-6.

37. Taglialatela, A., Lee, J., Azeroglu, B., Chen, X., Dello Stritto, M.R., Gouge, A., Lama-Diaz, T., Vaitsiankova, A., Leuzzi, G., Dela Cruz, F., et al. (2026). SMARCAL1 is a candidate therapeutic target for ALT-positive tumors. Genes Dev 40, 1283–1303. 10.1101/gad.353377.125.

38. Brown, A., Strickland, L.M., Erman, E.N., Pirozzi, C.J., Low, J.T., Diplas, B.H., Gibson, E., Shobande, M., Khambati, T., Krylova, M., et al. (2026). SMARCAL1 is a targetable synthetic lethal therapeutic vulnerability in ATRX-deficient gliomas that use alternative lengthening of telomeres. Neuro Oncol 28, 895–910. 10.1093/neuonc/noaf300.

39. Bennett, D., Wierdl, M., Chakraborty, S., Johnson, J.D., Akingbehin, V., Estevez-Prado, D., Feng, Y., Morsby, J.J., Harper, J., Mohammad Nezhady, M.A., et al. (2026). Tabular foundation model predicts alternative lengthening of telomeres (ALT) and identifies SMARCAL1 as a target in ALT-driven cancers. bioRxiv. 10.64898/2026.03.04.709438.

40. Ngoi, N.Y.L., Silverman, I.M., Johnson, A., Meng, C., Schonhoft, J.D., Zimmermann, M., Ulanet, D., Kim, H., Torrado, C., Salguero, C., et al. (2025). Exceptional response to the ATR inhibitor, camonsertib, in a patient with ALT+ metastatic melanoma. NPJ Precis Oncol 9, 227. 10.1038/s41698-025-01025-1.

41. Napier, C.E., Huschtscha, L.I., Harvey, A., Bower, K., Noble, J.R., Hendrickson, E.A., and Reddel, R.R. (2015). ATRX represses alternative lengthening of telomeres. Oncotarget 6, 16543–16558. 10.18632/oncotarget.3846.

42. Brosnan-Cashman, J.A., Yuan, M., Graham, M.K., Rizzo, A.J., Myers, K.M., Davis, C., Zhang, R., Esopi, D.M., Raabe, E.H., Eberhart, C.G., et al. (2018). ATRX loss induces multiple hallmarks of the alternative lengthening of telomeres (ALT) phenotype in human glioma cell lines in a cell line-specific manner. PLoS One 13, e0204159. 10.1371/journal.pone.0204159.

43. Diplas, B.H., He, X., Brosnan-Cashman, J.A., Liu, H., Chen, L.H., Wang, Z., Moure, C.J., Killela, P.J., Loriaux, D.B., Lipp, E.S., et al. (2018). The genomic landscape of TERT promoter wildtype-IDH wildtype glioblastoma. Nat Commun 9, 2087. 10.1038/s41467-018-04448-6.

44. de Nonneville, A., and Reddel, R.R. (2021). Alternative lengthening of telomeres is not synonymous with mutations in ATRX/DAXX. Nat Commun 12, 1552. 10.1038/s41467-021-21794-0.

45. Panier, S., Maric, M., Hewitt, G., Mason-Osann, E., Gali, H., Dai, A., Labadorf, A., Guervilly, J.H., Ruis, P., Segura-Bayona, S., et al. (2019). SLX4IP Antagonizes Promiscuous BLM Activity during ALT Maintenance. Mol Cell 76, 27–43 e11. 10.1016/j.molcel.2019.07.010.

46. Sieverling, L., Hong, C., Koser, S.D., Ginsbach, P., Kleinheinz, K., Hutter, B., Braun, D.M., Cortes-Ciriano, I., Xi, R., Kabbe, R., et al. (2020). Genomic footprints of activated telomere maintenance mechanisms in cancer. Nat Commun 11, 733. 10.1038/s41467-019-13824-9.

47. Lee, M., Teber, E.T., Holmes, O., Nones, K., Patch, A.M., Dagg, R.A., Lau, L.M.S., Lee, J.H., Napier, C.E., Arthur, J.W., et al. (2018). Telomere sequence content can be used to determine ALT activity in tumours. Nucleic Acids Res 46, 4903–4918. 10.1093/nar/gky297.

48. Muyas, F., Rodriguez, M.J.G., Cascao, R., Afonso, A., Sauer, C.M., Faria, C.C., Cortes-Ciriano, I., and Flores, I. (2024). The ALT pathway generates telomere fusions that can be detected in the blood of cancer patients. Nat Commun 15, 82. 10.1038/s41467-023-44287-8.

49. Tan, K.T., Slevin, M.K., Leibowitz, M.L., Garrity-Janger, M., Shan, J., Li, H., and Meyerson, M. (2024). Neotelomeres and telomere-spanning chromosomal arm fusions in cancer genomes revealed by longread sequencing. Cell Genom 4, 100588. 10.1016/j.xgen.2024.100588.

50. Pérot, G., Guerriau, C., Roussel, N., Sarot, E., Valle, C., Pomiès, P., Tirode, F., Poncet, D., and Chibon, F. (2026). Alternative Lengthening of Telomeres and CINSARC are interconnected toward nontranslocation-related sarcomas progression. bioRxiv, 2026.2001.2023.701253. 10.64898/2026.01.23.701253.

51. Wu, Y., Cai, Z., Cross, D., Noble, J.R., Prest, K., Littleboy, J., Cohen, S.B., Edlundh, B., Koh, J.M.S., Xu, R., et al. (2025). Large-scale drug sensitivity, gene dependency, and proteogenomic analyses of telomere maintenance mechanisms in cancer cells. Nat Commun 16, 11337. 10.1038/s41467-025-67190-w.

52. Zehir, A., Benayed, R., Shah, R.H., Syed, A., Middha, S., Kim, H.R., Srinivasan, P., Gao, J., Chakravarty, D., Devlin, S.M., et al. (2017). Mutational landscape of metastatic cancer revealed from prospective clinical sequencing of 10,000 patients. Nat Med 23, 703–713. 10.1038/nm.4333.

53. Cheng, D.T., Mitchell, T.N., Zehir, A., Shah, R.H., Benayed, R., Syed, A., Chandramohan, R., Liu, Z.Y., Won, H.H., Scott, S.N., et al. (2015). Memorial Sloan Kettering-Integrated Mutation Profiling of Actionable Cancer Targets (MSK-IMPACT): A Hybridization Capture-Based Next-Generation Sequencing Clinical Assay for Solid Tumor Molecular Oncology. J Mol Diagn 17, 251–264. 10.1016/j.jmoldx.2014.12.006.

54. Bandlamudi, C., Muldoon, D., de Bruijn, I., Zhang, M., Gormally, M.V., Harrold, E.C., Nandakumar, S., Smith, S.A., Jeng, M.Y., Woods, S., et al. (2026). Cancer type-specific variation in patterns of driver alterations across 50,000 tumors. Cancer Cell 44, 1097. 10.1016/j.ccell.2026.04.006.

55. Gupta, S., Vanderbilt, C.M., Lin, Y.T., Benhamida, J.K., Jungbluth, A.A., Rana, S., Momeni-Boroujeni, A., Chang, J.C., McFarlane, T., Salazar, P., et al. (2021). A Pan-Cancer Study of Somatic TERT Promoter Mutations and Amplification in 30,773 Tumors Profiled by Clinical Genomic Sequencing. J Mol Diagn 23, 253–263. 10.1016/j.jmoldx.2020.11.003.

56. Falcinelli, M., Dell’Omo, G., Grassi, E., Mariella, E., Leto, S.M., Scardellato, S., Lorenzato, A., Arena, S., Bertotti, A., Trusolino, L., et al. (2023). Colorectal cancer patient-derived organoids and cell lines harboring ATRX and/or DAXX mutations lack Alternative Lengthening of Telomeres (ALT). Cell Death Dis 14, 96. 10.1038/s41419-023-05640-3.

57. Samuels, D.C., Han, L., Li, J., Quanghu, S., Clark, T.A., Shyr, Y., and Guo, Y. (2013). Finding the lost treasures in exome sequencing data. Trends Genet 29, 593–599. 10.1016/j.tig.2013.07.006.

58. Gusev, A., Groha, S., Taraszka, K., Semenov, Y.R., and Zaitlen, N. (2021). Constructing germline research cohorts from the discarded reads of clinical tumor sequences. Genome Med 13, 179. 10.1186/s13073-021-00999-4.

59. Feuerbach, L., Sieverling, L., Deeg, K.I., Ginsbach, P., Hutter, B., Buchhalter, I., Northcott, P.A., Mughal, S.S., Chudasama, P., Glimm, H., et al. (2019). TelomereHunter - in silico estimation of telomere content and composition from cancer genomes. BMC Bioinformatics 20, 272. 10.1186/s12859-019-2851-0.

60. Nacev, B.A., Sanchez-Vega, F., Smith, S.A., Antonescu, C.R., Rosenbaum, E., Shi, H., Tang, C., Socci, N.D., Rana, S., Gularte-Merida, R., et al. (2022). Clinical sequencing of soft tissue and bone sarcomas delineates diverse genomic landscapes and potential therapeutic targets. Nat Commun 13, 3405. 10.1038/s41467-022-30453-x.

61. Gounder, M.M., Agaram, N.P., Trabucco, S.E., Robinson, V., Ferraro, R.A., Millis, S.Z., Krishnan, A., Lee, J., Attia, S., Abida, W., et al. (2022). Clinical genomic profiling in the management of patients with soft tissue and bone sarcoma. Nat Commun 13, 3406. 10.1038/s41467-022-30496-0.

62. Duan, S., Wong, T.F., Yang, X., Yang, H., Xi, H., Zhao, Y., Yao, Z.P., Zhai, Y., Liao, J., Wong, J.W.H., et al. (2026). Mechanistic insights into chromatin modulation by the “orphan” remodeler ATRX. Mol Cell. 10.1016/j.molcel.2026.09.013.

63. Mitson, M., Kelley, L.A., Sternberg, M.J., Higgs, D.R., and Gibbons, R.J. (2011). Functional significance of mutations in the Snf2 domain of ATRX. Hum Mol Genet 20, 2603–2610. 10.1093/hmg/ddr163.

64. Lundberg, S.M., and Lee, S.-I. (2017). A Unified Approach to Interpreting Model Predictions. Advances in Neural Information Processing Systems.

65. Koschmann, C., Calinescu, A.A., Nunez, F.J., Mackay, A., Fazal-Salom, J., Thomas, D., Mendez, F., Kamran, N., Dzaman, M., Mulpuri, L., et al. (2016). ATRX loss promotes tumor growth and impairs nonhomologous end joining DNA repair in glioma. Sci Transl Med 8. 10.1126/scitranslmed.aac8228.

66. Marinoni, I., Kurrer, A.S., Vassella, E., Dettmer, M., Rudolph, T., Banz, V., Hunger, F., Pasquinelli, S., Speel, E.J., and Perren, A. (2014). Loss of DAXX and ATRX are associated with chromosome instability and reduced survival of patients with pancreatic neuroendocrine tumors. Gastroenterology 146, 453–460 e455. 10.1053/j.gastro.2013.10.020.

67. Drews, R.M., Hernando, B., Tarabichi, M., Haase, K., Lesluyes, T., Smith, P.S., Morrill Gavarro, L., Couturier, D.L., Liu, L., Schneider, M., et al. (2022). A pan-cancer compendium of chromosomal instability. Nature 606, 976–983. 10.1038/s41586-022-04789-9.

68. Biondi, N., Ratto, M.L., Pal, R., Rausch, T., Stirl, S., Villacorta, L., Hadzic, A., Knotz, C., Sieverling, L., Woge, M.G., et al. (2026). Mapping the genomic and transcriptomic features associated with telomere maintenance mechanisms in complex karyotype sarcomas. bioRxiv. 10.64898/2026.05.17.725728.

69. Eckel-Passow, J.E., Lachance, D.H., Molinaro, A.M., Walsh, K.M., Decker, P.A., Sicotte, H., Pekmezci, M., Rice, T., Kosel, M.L., Smirnov, I.V., et al. (2015). Glioma Groups Based on 1p/19q, IDH, and TERT Promoter Mutations in Tumors. N Engl J Med 372, 2499–2508. 10.1056/NEJMoa1407279.

70. Wiestler, B., Capper, D., Holland-Letz, T., Korshunov, A., von Deimling, A., Pfister, S.M., Platten, M., Weller, M., and Wick, W. (2013). ATRX loss refines the classification of anaplastic gliomas and identifies a subgroup of IDH mutant astrocytic tumors with better prognosis. Acta Neuropathol 126, 443–451. 10.1007/s00401-013-1156-z.

71. Lee, Y.K., Park, N.H., and Lee, H. (2012). Prognostic value of alternative lengthening of telomeres-associated biomarkers in uterine sarcoma and uterine carcinosarcoma. Int J Gynecol Cancer 22, 434–441. 10.1097/IGC.0b013e31823ca017.

72. Jee, J., Fong, C., Pichotta, K., Tran, T.N., Luthra, A., Waters, M., Fu, C., Altoe, M., Liu, S.Y., Maron, S.B., et al. (2024). Automated real-world data integration improves cancer outcome prediction. Nature 636, 728–736. 10.1038/s41586-024-08167-5.

73. Castillon, V.J., Xie, A.X., Boscenco, S., Tse, E., Ruthen, N., Wang, J., Bakouny, Z., Waters, M., Fu, C., Fong, C., et al. (2026). A health-system-scale, episode-resolved multimodal atlas of cancer cachexia. Nat Med. 10.1038/s41591-026-04689-9.

74. de Nonneville, A., Salas, S., Bertucci, F., Sobinoff, A.P., Adelaide, J., Guille, A., Finetti, P., Noble, J.R., Churikov, D., Chaffanet, M., et al. (2022). TOP3A amplification and ATRX inactivation are mutually exclusive events in pediatric osteosarcomas using ALT. EMBO Mol Med 14, e15859. 10.15252/emmm.202215859.

75. Garcia-Cao, M., Gonzalo, S., Dean, D., and Blasco, M.A. (2002). A role for the Rb family of proteins in controlling telomere length. Nat Genet 32, 415–419. 10.1038/ng1011.

76. Gonzalo, S., Garcia-Cao, M., Fraga, M.F., Schotta, G., Peters, A.H., Cotter, S.E., Eguia, R., Dean, D.C., Esteller, M., Jenuwein, T., and Blasco, M.A. (2005). Role of the RB1 family in stabilizing histone methylation at constitutive heterochromatin. Nat Cell Biol 7, 420–428. 10.1038/ncb1235.

77. Gonzalez-Vasconcellos, I., Schneider, R., Anastasov, N., Alonso-Rodriguez, S., Sanli-Bonazzi, B., Fernandez, J.L., and Atkinson, M.J. (2017). The Rb1 tumour suppressor gene modifies telomeric chromatin architecture by regulating TERRA expression. Sci Rep 7, 42056. 10.1038/srep42056.

78. Wu, L., Multani, A.S., He, H., Cosme-Blanco, W., Deng, Y., Deng, J.M., Bachilo, O., Pathak, S., Tahara, H., Bailey, S.M., et al. (2006). Pot1 deficiency initiates DNA damage checkpoint activation and aberrant homologous recombination at telomeres. Cell 126, 49–62. 10.1016/j.cell.2006.05.037.

79. Laemmerer, A., Lehmann, C., Mayr, L., Bruckner, K., Gabler, L., Senfter, D., Meyer, P., Balber, T., Pirker, C., Jaunecker, C.N., et al. (2025). Alternative lengthening of telomere-based immortalization renders H3G34R-mutant diffuse hemispheric glioma hypersensitive to PARP inhibitor combination regimens. Neuro Oncol 27, 811–827. 10.1093/neuonc/noae228.

80. Le, D.T., Durham, J.N., Smith, K.N., Wang, H., Bartlett, B.R., Aulakh, L.K., Lu, S., Kemberling, H., Wilt, C., Luber, B.S., et al. (2017). Mismatch repair deficiency predicts response of solid tumors to PD-1 blockade. Science 357, 409–413. 10.1126/science.aan6733.

81. Le, D.T., Uram, J.N., Wang, H., Bartlett, B.R., Kemberling, H., Eyring, A.D., Skora, A.D., Luber, B.S., Azad, N.S., Laheru, D., et al. (2015). PD-1 Blockade in Tumors with Mismatch-Repair Deficiency. N Engl J Med 372, 2509–2520. 10.1056/NEJMoa1500596.

82. Marabelle, A., Fakih, M., Lopez, J., Shah, M., Shapira-Frommer, R., Nakagawa, K., Chung, H.C., Kindler, H.L., Lopez-Martin, J.A., Miller, W.H., Jr., et al. (2020). Association of tumour mutational burden with outcomes in patients with advanced solid tumours treated with pembrolizumab: prospective biomarker analysis of the multicohort, open-label, phase 2 KEYNOTE-158 study. Lancet Oncol 21, 1353–1365. 10.1016/S1470-2045(20)30445-9.

83. Samstein, R.M., Lee, C.H., Shoushtari, A.N., Hellmann, M.D., Shen, R., Janjigian, Y.Y., Barron, D.A., Zehir, A., Jordan, E.J., Omuro, A., et al. (2019). Tumor mutational load predicts survival after immunotherapy across multiple cancer types. Nat Genet 51, 202–206. 10.1038/s41588-018-0312-8.

84. Hoadley, K.A., Yau, C., Hinoue, T., Wolf, D.M., Lazar, A.J., Drill, E., Shen, R., Taylor, A.M., Cherniack, A.D., Thorsson, V., et al. (2018). Cell-of-Origin Patterns Dominate the Molecular Classification of 10,000 Tumors from 33 Types of Cancer. Cell 173, 291–304 e296. 10.1016/j.cell.2018.03.022.

85. Cerami, E., Gao, J., Dogrusoz, U., Gross, B.E., Sumer, S.O., Aksoy, B.A., Jacobsen, A., Byrne, C.J., Heuer, M.L., Larsson, E., et al. (2012). The cBio cancer genomics portal: an open platform for exploring multidimensional cancer genomics data. Cancer Discov 2, 401–404. 10.1158/2159-8290.CD-12-0095.

86. Gao, J., Aksoy, B.A., Dogrusoz, U., Dresdner, G., Gross, B., Sumer, S.O., Sun, Y., Jacobsen, A., Sinha, R., Larsson, E., et al. (2013). Integrative analysis of complex cancer genomics and clinical profiles using the cBioPortal. Sci Signal 6, pl1. 10.1126/scisignal.2004088.

87. Kundra, R., Zhang, H., Sheridan, R., Sirintrapun, S.J., Wang, A., Ochoa, A., Wilson, M., Gross, B., Sun, Y., Madupuri, R., et al. (2021). OncoTree: A Cancer Classification System for Precision Oncology. JCO Clin Cancer Inform 5, 221–230. 10.1200/CCI.20.00108.

88. Barthel, F.P., Wei, W., Tang, M., Martinez-Ledesma, E., Hu, X., Amin, S.B., Akdemir, K.C., Seth, S., Song, X., Wang, Q., et al. (2017). Systematic analysis of telomere length and somatic alterations in 31 cancer types. Nat Genet 49, 349–357. 10.1038/ng.3781.

89. Li, H., Handsaker, B., Wysoker, A., Fennell, T., Ruan, J., Homer, N., Marth, G., Abecasis, G., Durbin, R., and Genome Project Data Processing, S. (2009). The Sequence Alignment/Map format and SAMtools. Bioinformatics 25, 2078–2079. 10.1093/bioinformatics/btp352.

90. Quinlan, A.R., and Hall, I.M. (2010). BEDTools: a flexible suite of utilities for comparing genomic features. Bioinformatics 26, 841–842. 10.1093/bioinformatics/btq033.

91. Louis, D.N., Perry, A., Wesseling, P., Brat, D.J., Cree, I.A., Figarella-Branger, D., Hawkins, C., Ng, H.K., Pfister, S.M., Reifenberger, G., et al. (2021). The 2021 WHO Classification of Tumors of the Central Nervous System: a summary. Neuro Oncol 23, 1231–1251. 10.1093/neuonc/noab106.

92. Brat, D.J., Aldape, K., Colman, H., Holland, E.C., Louis, D.N., Jenkins, R.B., Kleinschmidt-DeMasters, B.K., Perry, A., Reifenberger, G., Stupp, R., et al. (2018). cIMPACT-NOW update 3: recommended diagnostic criteria for “Diffuse astrocytic glioma, IDH-wildtype, with molecular features of glioblastoma, WHO grade IV”. Acta Neuropathol 136, 805–810. 10.1007/s00401-018-1913-0.

93. Shen, R., and Seshan, V.E. (2016). FACETS: allele-specific copy number and clonal heterogeneity analysis tool for high-throughput DNA sequencing. Nucleic Acids Res 44, e131. 10.1093/nar/gkw520.

94. Jonsson, P., Lin, A.L., Young, R.J., DiStefano, N.M., Hyman, D.M., Li, B.T., Berger, M.F., Zehir, A., Ladanyi, M., Solit, D.B., et al. (2019). Genomic Correlates of Disease Progression and Treatment Response in Prospectively Characterized Gliomas. Clin Cancer Res 25, 5537–5547. 10.1158/1078-0432.CCR-19-0032.

95. Heaphy, C.M., Patel, S., Smith, K., Wondisford, A.R., Lynskey, M.L., O’Sullivan, R.J., Fuhrer, K., Han, X., Seethala, R.R., Liu, T.C., et al. (2025). Detection of Alternative Lengthening of Telomeres via Chromogenic In Situ Hybridization for the Prognostication of PanNETs and Other Neoplasms. Mod Pathol 38, 100651. 10.1016/j.modpat.2024.100651.

96. Momeni-Boroujeni, A., Yousefi, E., Gupta, S., Benayed, R., Berger, M.F., Ladanyi, M., Monroe, R., Kim, J., Jungbluth, A., Weigelt, B., and Park, K.J. (2022). Evaluation of TERT mRNA expression using RNAscope(R): A potential histopathologic diagnostic and prognostic tool. Pathol Res Pract 233, 153892. 10.1016/j.prp.2022.153892.

97. Cheng, J., Novati, G., Pan, J., Bycroft, C., Zemgulyte, A., Applebaum, T., Pritzel, A., Wong, L.H., Zielinski, M., Sargeant, T., et al. (2023). Accurate proteome-wide missense variant effect prediction with AlphaMissense. Science 381, eadg7492. 10.1126/science.adg7492.

98. Westfall, P.H., and Young, S.S. (1993). Resampling-based multiple testing: examples and methods for P-value adjustment (Wiley).

99. Meng, E.C., Goddard, T.D., Pettersen, E.F., Couch, G.S., Pearson, Z.J., Morris, J.H., and Ferrin, T.E. (2023). UCSF ChimeraX: Tools for structure building and analysis. Protein Sci 32, e4792. 10.1002/pro.4792.

100. Cardoso, C., Timsit, S., Villard, L., Khrestchatisky, M., Fontes, M., and Colleaux, L. (1998). Specific interaction between the XNP/ATR-X gene product and the SET domain of the human EZH2 protein. Hum Mol Genet 7, 679–684. 10.1093/hmg/7.4.679.

101. Elsasser, S.J., Huang, H., Lewis, P.W., Chin, J.W., Allis, C.D., and Patel, D.J. (2012). DAXX envelops a histone H3.3-H4 dimer for H3.3-specific recognition. Nature 491, 560–565. 10.1038/nature11608.

102. Escobar-Cabrera, E., Okon, M., Lau, D.K., Dart, C.F., Bonvin, A.M., and McIntosh, L.P. (2011). Characterizing the N- and C-terminal Small ubiquitin-like modifier (SUMO)-interacting motifs of the scaffold protein DAXX. J Biol Chem 286, 19816–19829. 10.1074/jbc.M111.231647.

103. Iwase, S., Xiang, B., Ghosh, S., Ren, T., Lewis, P.W., Cochrane, J.C., Allis, C.D., Picketts, D.J., Patel, D.J., Li, H., and Shi, Y. (2011). ATRX ADD domain links an atypical histone methylation recognition mechanism to human mental-retardation syndrome. Nat Struct Mol Biol 18, 769–776. 10.1038/nsmb.2062.

104. Tang, J., Wu, S., Liu, H., Stratt, R., Barak, O.G., Shiekhattar, R., Picketts, D.J., and Yang, X. (2004). A novel transcription regulatory complex containing death domain-associated protein and the ATR-X syndrome protein. J Biol Chem 279, 20369–20377. 10.1074/jbc.M401321200.

105. Niu, B., Ye, K., Zhang, Q., Lu, C., Xie, M., McLellan, M.D., Wendl, M.C., and Ding, L. (2014). MSIsensor: microsatellite instability detection using paired tumor-normal sequence data. Bioinformatics 30, 1015–1016. 10.1093/bioinformatics/btt755.

106. Darmofal, M., Suman, S., Atwal, G., Toomey, M., Chen, J.F., Chang, J.C., Vakiani, E., Varghese, A.M., Balakrishnan Rema, A., Syed, A., et al. (2024). Deep-Learning Model for Tumor-Type Prediction Using Targeted Clinical Genomic Sequencing Data. Cancer Discov 14, 1064–1081. 10.1158/2159-8290.CD-23-0996.

107. Ziegler, J., Hechtman, J.F., Rana, S., Ptashkin, R.N., Jayakumaran, G., Middha, S., Chavan, S.S., Vanderbilt, C., DeLair, D., Casanova, J., et al. (2025). A deep multiple instance learning framework improves microsatellite instability detection from tumor next generation sequencing. Nat Commun 16, 136. 10.1038/s41467-024-54970-z.

108. Smid, M., Hoes, M., Sieuwerts, A.M., Sleijfer, S., Zhang, Y., Wang, Y., Foekens, J.A., and Martens, J.W. (2011). Patterns and incidence of chromosomal instability and their prognostic relevance in breast cancer subtypes. Breast Cancer Res Treat 128, 23–30. 10.1007/s10549-010-1026-5.

109. Bielski, C.M., Zehir, A., Penson, A.V., Donoghue, M.T.A., Chatila, W., Armenia, J., Chang, M.T., Schram, A.M., Jonsson, P., Bandlamudi, C., et al. (2018). Genome doubling shapes the evolution and prognosis of advanced cancers. Nat Genet 50, 1189–1195. 10.1038/s41588-018-0165-1.

110. Chakravarty, D., Gao, J., Phillips, S.M., Kundra, R., Zhang, H., Wang, J., Rudolph, J.E., Yaeger, R., Soumerai, T., Nissan, M.H., et al. (2017). OncoKB: A Precision Oncology Knowledge Base. JCO Precis Oncol 2017. 10.1200/PO.17.00011.

111. Suehnholz, S.P., Nissan, M.H., Zhang, H., Kundra, R., Nandakumar, S., Lu, C., Carrero, S., Dhaneshwar, A., Fernandez, N., Xu, B.W., et al. (2024). Quantifying the Expanding Landscape of Clinical Actionability for Patients with Cancer. Cancer Discov 14, 49–65. 10.1158/2159-8290.CD-23-0467.

112. Macintyre, G., Goranova, T.E., De Silva, D., Ennis, D., Piskorz, A.M., Eldridge, M., Sie, D., Lewsley, L.A., Hanif, A., Wilson, C., et al. (2018). Copy number signatures and mutational processes in ovarian carcinoma. Nat Genet 50, 1262–1270. 10.1038/s41588-018-0179-8.

113. Nguyen, B., Fong, C., Luthra, A., Smith, S.A., DiNatale, R.G., Nandakumar, S., Walch, H., Chatila, W.K., Madupuri, R., Kundra, R., et al. (2022). Genomic characterization of metastatic patterns from prospective clinical sequencing of 25,000 patients. Cell 185, 563–575 e511. 10.1016/j.cell.2022.01.003.

